# A 19-gene transcriptomic signature associated with immune infiltration and overall survival in triple-negative breast cancer

**DOI:** 10.64898/2026.11.30.26369311

**Authors:** Carlos Fernandez-Lozano, Lucía Martínez-Rodríguez, Patricia V.-del-Río

## Abstract

**Background:** Multigene assays developed for oestrogen-receptor-positive or mixed-subtype disease underperform in triple-negative breast cancer (TNBC), and TNBC-specific signatures rarely report cross-platform validation or time-dependent effects.

**Methods:** We derived TNBC-19, a 19-gene overall survival signature, by lasso-penalised Cox regression in 572 patients of the population-based SCAN-B RNA-sequencing cohort, with a 143-patient hold-out and nested cross-validation. External cohorts were TCGA-BRCA (n = 115), METABRIC (n = 276, microarray, 18 of 19 genes), FUSCC-TNBC (n = 357, recurrence-free survival) and a spatial transcriptomics series (n = 92). We estimated concordance indices and hazard ratios (HR) per standard deviation, pooled them by fixed-effect meta-analysis, split follow-up post hoc at five years and compared TNBC-19 with published signatures.

**Results:** Discrimination was modest (nested cross-validation concordance 0.588, 95% CI 0.548–0.628, hold-out 0.595). The four cohorts measuring all 19 genes pooled to an HR of 1.41 (1.18–1.70), with 1.43 (0.94–2.19) in the spatial series. In METABRIC the HR was 1.27 (1.08–1.49), with no significant gain over clinical variables (*p* = 0.064). Within five years HRs ranged from 1.27 to 1.61, and thereafter were 0.94 (0.71–1.26) in METABRIC and 1.69 (0.88–3.24) in the spatial series. The score correlated negatively with immune gene sets (*ρ* down to *−*0.67, SCAN-B) and stromal tumour-infiltrating lymphocytes (*ρ* = *−*0.44, spatial series).

**Conclusions:** TNBC-19 correlates inversely with immune infiltration and carries modest prognostic information, directionally consistent within five years of diagnosis. Whether the association persists thereafter is unresolved. Adequately powered RNA-sequencing validation with stromal lymphocyte assessment should precede prospective evaluation.

## Introduction

Breast cancer is the most frequently diagnosed cancer and the leading cause of cancer death among women globally, with an estimated 2.3 million new cases and 670,000 deaths in 2022 [1]. Triple-negative breast cancer (TNBC) accounts for approximately 15% of cases and is defined by the absence of oestrogen receptor (ER), progesterone receptor and human epidermal growth factor receptor 2 (HER2) expression [2]. Compared with receptor-positive subtypes, TNBC is associated with a younger age at diagnosis, higher histological grade, a distinct metastatic pattern and a worse short-term prognosis. Its recurrence risk is highest during the initial years after diagnosis and declines thereafter [3]. The clinical challenge is compounded by the lack of targeted treatments analogous to endocrine therapy for ER-positive tumours or HER2-directed agents for HER2-positive disease [4]. Although recent advances include chemoimmunotherapy in the neoadjuvant setting [5], outcomes in TNBC remain heterogeneous and identifying patients at the greatest risk of early death remains an important unmet need [6].

Established multigene prognostic assays, such as the Prediction Analysis of Microarray 50 (PAM50) classifier [7], OncotypeDX [8] and MammaPrint [9, 10], were developed using mixed-subtype or predominantly ER-positive cohorts. The biological axes captured by these assays (e.g., luminal-versus-basal, proliferation-dominated recurrence risk) vary little within the TNBC subtype [11], so their prognostic discrimination in TNBC is expected to be limited. Our benchmark of PAM50 and OncotypeDX gene-set proxies and the released PAM50 risk-of-recurrence score is consistent with this expectation (see Results). A growing number of TNBC-specific transcriptomic signatures have been proposed over the last four years, focusing on ferroptosis [12], cuproptosis [13], epithelial–mesenchymal transition (EMT) [14], B-cell immunity [15] and other biological programmes [16]. However, most such signatures are developed using a single cohort (frequently The Cancer Genome Atlas, or TCGA), and are seldom validated externally on a platform other than RNA sequencing (RNA-seq). Furthermore, their prognostic performance is generally reported using summary hazard ratios without assessing whether the prognostic effect remains constant over time. Transparent reporting of candidate biomarker limitations is also inconsistent [17–19].

Additional evidence points to a distinct biological axis that may help explain prognosis in TNBC: the balance between tumour-infiltrating immune cells and the tumour’s intrinsic proliferative or mesenchymal programme. The Lehmann [20] and Burstein [21] classifications separate immune-active subtypes (Lehmann immunomodulatory (IM) and Burstein basal-like immune-activated (BLIA)) from immune-suppressed or mesenchymal subtypes (Burstein basal-like immune-suppressed (BLIS) and Lehmann mesenchymal (M)), which have markedly different outcomes. The percentage of tumour-infiltrating lymphocytes (TILs) assessed in haematoxylin–eosin-stained sections is a validated continuous prognostic variable in TNBC, in both adjuvant [22] and neoadjuvant [23] cohorts. In addition, subtypes defined by the spatial localisation of CD8^+^ T cells further stratify outcomes through their transcriptomic surrogates [24]. Taken together, these findings suggest that a quantitative transcriptomic score reflecting this immune-infiltration axis could integrate a body of biological and prognostic information currently assessed using separate approaches. This would, however, require external validation and transparent reporting of the limitations.

Here we present TNBC-19, a 19-gene signature for overall survival (OS) developed using Cox regression with the least absolute shrinkage and selection operator (LASSO) in 572 TNBC patients from the population-based Sweden Cancerome Analysis Network–Breast (SCAN-B) cohort [25, 26]. We evaluated the signature in four independent cohorts. The first three were the TNBC series of the TCGA breast invasive carcinoma project (TCGA-BRCA) [27], of the Molecular Taxonomy of Breast Cancer International Consortium (METABRIC) [28, 29] and of Fudan University Shanghai Cancer Center (FUSCC), a cohort of Chinese patients [30, 31]. The fourth was the spatial transcriptomics TNBC series reported by Wang et al. [32] (hereafter Wang), which includes pathologist-assessed immune infiltration. Our contribution is threefold. First, we report an internal estimate of discrimination from a nested cross-validation that repeats the full derivation. We pair it with an external validation that states three limitations. METABRIC, the external cohort with the most events, is profiled on a microarray that lacks one of the 19 signature genes, proportional hazards are violated in METABRIC, and the estimate does not reach significance in TCGA, FUSCC or Wang, the three external cohorts with fewer events than METABRIC. FUSCC also differs in endpoint (recurrence-free survival) and ancestry (Chinese patients). Second, we examine whether the prognostic effect is constant over time. The hazard ratio (HR) per 1 standard deviation (SD) in the first five years lay between 1.27 and 1.61 across cohorts (pooled 1.42). Of the two cohorts with enough late events, METABRIC showed attenuation after five years and Wang did not, although the difference between them was not significant. Whether the signature is better suited to early risk stratification than to long-horizon prediction therefore remains open. Third, we characterise the biological axis reflected by the score, integrating transcription factor activity (CollecTRI regulons scored with a univariate linear model, ULM), immune cell infiltration (immune gene sets, most abridged from the Bindea immunome, scored by single-sample gene set enrichment analysis, ssGSEA) and marker-based TNBC subtyping. In SCAN-B the score tracks, in a continuous form, the immune-infiltration axis that underlies established prognostic distinctions in this disease, and in Wang it correlates negatively with pathologist-assessed stromal TILs. The full pipeline, with all random seeds, dataset versions and package versions fixed, is released to facilitate reuse and independent auditing.

## Methods

### Cohorts and preprocessing

Five independent cohorts of patients with TNBC confirmed by immunohistochemistry (negative for ER, progesterone receptor and HER2) were analysed (Fig. S1, Tables 1 and S1). The discovery cohort was the 2022 release of SCAN-B (Mendeley Data version 3) [33], which provides population-based RNA-seq with a long clinical follow-up [25, 26]. From 9,206 profiled samples, we selected the subset annotated as ClinGroup = TNBC (n = 874 samples, representing 715 unique patients after technical replicates were removed by keeping, for each patient, the sample with the lowest FRACTION_DUPLICATION), filtered genes with more than 20% zero-expression samples and retained protein-coding genes annotated in org.Hs.eg.db, leaving 15,472 genes. The patients were split 80/20 into training (n = 572, 164 OS events) and hold-out test (n = 143, 32 events), with a fixed random seed. Gene expression, in fragments per kilobase of transcript per million mapped reads (FPKM), was transformed to log_2_(FPKM + 1).

External validation used four publicly available TNBC cohorts. TCGA-BRCA expression values (fpkm_unstrand, stored in a SummarizedExperiment object) were retrieved from the Genomic Data Commons (GDC) of the National Cancer Institute [34] and restricted to primary TNBC tumours confirmed by immunohistochemistry (IHC) with survival data available (n = 115 tumour samples, 18 OS events) [27]. One patient contributed two aliquots from the same tumour, both of which were censored. Keeping a single aliquot (114 patients) left the concordance index (*C*-index) unchanged (0.638) and moved the HR per 1-SD from 1.70 to 1.71. METABRIC clinical annotation and the complete microarray expression profile (brca_metabric_mrna, Illumina HT-12 v3, log2 intensities of 19,850 genes) were obtained from cBioPortal [35, 36] (study brca_metabric, portal version 7.2.0, retrieved on 25 October 2026) [37], and TNBC samples were selected by ER_IHC, PR_STATUS and HER2_STATUS all negative (n = 276, 146 OS events) [28, 29]. Gene symbols were matched as released, except that open reading frame symbols, which cBioPortal presents in upper case (for example C19ORF33), were converted to the format used by the HUGO Gene Nomenclature Committee. HNRNPH2 is not in this profile, so METABRIC was scored with the frozen coefficients of the other 18 signature genes. In SCAN-B test, TCGA and FUSCC, where all 19 genes are measured, the score without HNRNPH2 correlated with the full score at Pearson *r ≥* 0.9995, and omitting the gene changed the *C*-index by at most 0.009 and the HR per 1-SD by at most 0.007. FUSCC-TNBC RNA-seq FPKM data (hg38) were obtained from figshare [31, 38], and recurrence-free survival (RFS) from supplementary Table S1 of Jiang et al. [30] (n = 357, 49 RFS events). The fourth external cohort was the spatial transcriptomics TNBC series of Wang et al. [32], released on Zenodo [39]. This comprises 94 tumour samples from 92 patients with early TNBC who underwent upfront surgery at a single centre between 2000 and 2016. The patients were selected to have about five years of follow-up unless an event occurred earlier. Bulk RNA-seq data for the same tumours (Salmon counts) and pathologist assessments of stromal TILs, CD3 and CD20 are available. The two samples with no OS are relapses of patients already in the series and were excluded, leaving 92 patients with 21 OS events. Gene expression was converted to log_2_(CPM + 1), where CPM denotes counts per million.

The Wang cohort was treated as supporting rather than confirmatory evidence. Its primary endpoint was OS without administrative censoring, and its primary statistics were the HR per 1-SD and Harrell’s *C*-index. The estimate was considered consistent with the other cohorts when the HR was above 1 and its confidence interval contained the pooled HR of the other three cohorts scored on the full panel (SCAN-B test, TCGA and FUSCC). The estimate was added to the fixed-effect meta-analysis regardless of this criterion. The secondary analyses were a period-split model, a family of seven exploratory Cox models with Benjamini–Hochberg (BH) correction, an exploratory multivariable model (described with the clinical integration analyses below) and exploratory analyses of immune and spatial correlates, which included Cox models stratified by spatial archetype in SCAN-B test (full panel) and METABRIC (the 7-gene subset described below). The seven exploratory Cox models, the comparison of the score across the immune, molecular and spatial groups of the series and the archetype-stratified models are reported in Table S2.

### Signature derivation by LASSO-Cox

Univariate Cox regression of OS on each of the 15,472 training genes (Wald test) identified 2,344 genes meeting the raw *p*-value threshold (*p <* 0.05) as a pre-filter. These genes, z-scored with the training mean and SD, and age on its original scale as an unpenalised covariate were entered into the penalised Cox regression implemented in `glmnet::cv.glmnet (family = “cox”, alpha = 1, standardize = FALSE`, 10-fold cross-validated deviance with an explicit foldid and a fixed seed) [40–43]. The cross-validated deviance was computed but not used to choose *λ*, because *λ*_1se_ (0.098) retained no gene and *λ*_min_ (0.042) retained 66. Instead, *λ* was set to the value on the fitted path whose number of non-zero gene coefficients was closest to a target of 20, the largest such value on ties. No value on the path gave exactly 20 genes, but the rule selected 19 (*λ* = 0.065), hence the name. Because a deployed prognostic signature must be a single fixed panel, these 19 genes and their coefficients (Table S3) were frozen and applied unchanged to every cohort, with per-gene z-scores (described below) recalculated within each cohort. The pipeline re-derives the panel in every run and stops unless it reproduces the frozen genes, in the same order, and their coefficients within an absolute tolerance of 10*^−^*^10^. For descriptive purposes only, a BH correction of the same univariate tests [44] identified 809 genes at a false discovery rate (FDR) *<* 0.10.

### Risk score and portability across cohorts

For each patient the risk score was calculated as risk = ∑^19^_*i*=1_*β_i_ z_i_*, where *β_i_* is the LASSO-Cox coefficient estimated in SCAN-B training and *z_i_* is the z-score for gene *i* calculated *within* the local cohort (in METABRIC the score was calculated using the 18 measured genes). Local z-scoring allows the beta coefficients to be applied across platforms with different dynamic ranges (microarray vs. RNA-seq) without an explicit batch-correction step. In SCAN-B test, the main HR per 1-SD and the proportional hazards and time-split analyses, including the early-window meta-analysis, instead used the training mean and SD. This gave the same *C*-index (0.595) and an HR per 1-SD of 1.51 rather than 1.52. The pooled meta-analyses of the full panel and the 7-gene subset, the comparison with IGG and the archetype analysis all used within-cohort z-scores in SCAN-B test, as in the other cohorts. The effect of per-cohort z-scoring was examined using principal component analysis of the 18 signature genes measured in SCAN-B test, TCGA and METABRIC (Fig. S2). Age was included in the derivation model, unpenalised and on its original scale (in the SCAN-B release, age is coded into 5-year bands). The frozen risk score applied to every cohort contains the 19 gene terms only and excludes age. For sensitivity analyses, two subsets of the panel were also scored using their frozen coefficients: a 7-gene subset (CDH17, RBM3, CD79A, PRSS35, GBP2, HEYL and TNFAIP8L1), which was also used as a secondary panel in the Wang cohort, and its complement, the remaining 12 genes.

### Primary and confirmatory discrimination

Discrimination was assessed using Harrell’s *C*-index [45], with 95% confidence intervals (CIs) calculated from the asymptotic variance returned by survival::concordance. The percentile bootstrap intervals (*B* = 1,000) computed for SCAN-B test, TCGA and METABRIC were concordant with the asymptotic ones. The primary internal estimate was obtained from a nested 10-fold cross-validation of the full SCAN-B cohort (n = 715, 196 events), with the complete derivation repeated within each outer training fold [46]. Each fold applied univariate screening at raw *p <* 0.05 (2,179 to 3,153 genes), z-scored each gene using the fold-specific training mean and SD, and fitted a LASSO-Cox model with age as an unpenalised covariate. The penalty parameter *λ* was selected using the same rule: the value on the fold’s path that produced the gene count closest to 20. Because *λ* was fixed by the gene-count target rather than selected through inner cross-validation, no parameter was tuned in the inner loop. The procedure therefore represents a cross-validation of the full derivation pipeline. Held-out patients were scored with the gene terms only, as in the frozen signature, and the out-of-fold scores were pooled to compute the *C*-index. This design estimates the performance of the derivation procedure, rather than that of the single frozen panel. The single-split SCAN-B test is reported as a confirmatory check, while TCGA, METABRIC, FUSCC and Wang serve as external validation cohorts. The time-dependent area under the receiver operating characteristic curve (AUC) at 3, 5 and 10 years followed the cumulative-dynamic definition [47] and was computed with the inverse-probability-of-censoring-weighted estimator implemented in timeROC [48].

The calibration at 5 years was assessed by grouping patients into quintiles of predicted 5-year event probability and comparing the mean predicted probability of each quintile with its Kaplan–Meier estimate. Calibration in magnitude requires a correct baseline hazard as well as correctly specified relative risks [49]. External recalibration therefore involved re-estimating both the linear predictor coefficient and the baseline hazard in the external cohort, recalibrating absolute 5-year risks and not only the relative risks. The integrated Brier score (IBS) [50] was computed with pec [51] and decision curve analysis [52] with dcurves.

### Sensitivity analyses and proportional hazards

The proportional hazards assumption of the Cox model was tested separately for each cohort using scaled Schoenfeld residuals (survival::cox.zph with the Kaplan–Meier time transform, applied to the Cox model of the score) [53]. Prompted by the global violation in METABRIC (*p <* 0.05), all the cohorts were re-analysed using three complementary approaches: a time-varying coefficient Cox model including the interaction risk *×* log(*t*), a period-split Cox model with separate hazard ratios for the [0, 5) year and *≥* 5 year intervals, and a 5-year landmark analysis restricted to patients who remained event-free at the landmark [54]. Late-window estimates were interpreted only for cohorts with at least 10 late events. The late-window hazard ratios for the cohorts meeting this criterion were compared post hoc using a *z* test of the difference between their log hazard ratios. Between-cohort heterogeneity in the early-window (0–5 year) hazard ratios was summarised using a fixed-effect meta-analysis on the log scale, reporting Cochran’s *Q* and *I*^2^. The same fixed-effect inverse-variance method was used to pool the log HR per within-cohort SD of the full panel across SCAN-B test, TCGA, FUSCC and Wang (and separately across the three OS cohorts among them), of the full panel across all five cohorts, with METABRIC scored on its 18 measured genes, and of the 7-gene subset across all five cohorts. Pooled estimates that include FUSCC therefore combine OS with an RFS endpoint. For each cohort, we also derived, post hoc, the minimum detectable hazard ratio per 1-SD, based on its observed number of events and assuming 80% power at a two-sided *α* = 0.05. This clarifies the effect sizes that could be detected in each cohort and avoids non-significant estimates being interpreted as evidence of no effect.

Stability of gene selection was assessed within the nested cross-validation by recording the genes selected in each outer fold and their overlap with the frozen panel. The derivation choices were also varied by refitting the model on the SCAN-B training set and evaluating it in SCAN-B test: the *λ* rule (closest to 20 genes, *λ*_min_ and *λ*_1se_) and the screen (raw *p <* 0.05, BH FDR *<* 0.10 and no screen). The *λ* rules were also compared within a 10-fold cross-validation of the training set. These analyses score the selected genes together with age. Their *C*-indices are therefore not comparable with the gene-only estimates.

### Mechanism: transcription factor activity and immune context

Transcription factor (TF) activity in each sample was inferred using ULM, as implemented in decoupleR::run_ulm. A minimum regulon size of 5 targets was required. The analysis used log-scale expression without per-gene standardisation (log_2_(FPKM + 1) in SCAN-B and TCGA, the released log2 intensities in METABRIC) and the CollecTRI signed prior knowledge network [55, 56]. The CollecTRI regulon was downloaded once, on 5 August 2026, from the OmniPath REST API [57] (https://omnipathdb.org/interactions?datasets=collectri). The sign of each interaction was taken from the consensus fields where available. Self-loops were removed, and for each (source, target) pair the majority sign was retained. Tied or unsigned pairs were discarded. The result (61,036 signed interactions, 1,196 TFs) is versioned with the analysis code and loaded from that file in each run, so the prior network is identical across runs. Univariate Cox regression of OS against each TF activity was performed with BH correction within each cohort. TFs that were significant in SCAN-B (FDR *<* 0.05) were then tested in METABRIC and TCGA. Those with the same direction and nominal *p <* 0.05 in METABRIC were labelled as direction-concordant.

Immune infiltration was estimated using ssGSEA with GSVA::gsva across ten immune gene sets: eight cell-type sets abridged from the Bindea immunome and adapted to TNBC (CD8^+^ T cells, cytotoxic cells, general TILs, regulatory T cells, T helper 1 cells, B cells, natural killer cells and macrophages) and two functional sets, an interferon and a T-cell exhaustion signature [58–60]. Spearman correlations between each gene-set score and the TNBC-19 risk were reported with BH adjustment, and each gene-set score was also related to OS by univariate Cox regression in the full SCAN-B cohort. In the Wang cohort, the score was correlated with pathologist-assessed stromal TIL levels and CD3 and CD20 measurements, without reference to outcome. It was also correlated with the mean z-score of the tertiary lymphoid structure (TLS) signature reported in that study, calculated using the 29 of its 30 genes available in the bulk data. This analysis was performed both with and without CD79A, the only gene shared by the TLS signature and TNBC-19 [32]. The confidence intervals of these Spearman correlations used the Fisher transformation with the Bonett–Wright variance. The distribution of the score across the pathologist-defined tumour immune microenvironment (TIME) classes, the molecular subtypes and the spatial archetypes provided with the series was compared with the Kruskal–Wallis test. Wang et al. also assigned their spatial archetypes to SCAN-B and METABRIC tumours, so in an exploratory analysis we stratified the Cox model of the score by archetype in SCAN-B test (full panel) and METABRIC (7-gene subset).

TNBC molecular subtypes were assigned using a marker-based classifier that employed signed z-scores. Each subtype was scored as the mean z-score of its up-regulated panel genes minus that of its down-regulated genes, and the highest-scoring subtype was assigned. The classifier used expanded panels for the six Lehmann 2011 subtypes (BL1, BL2, IM, LAR, M and MSL) and the four Burstein 2015 subtypes (LAR, MES, BLIS and BLIA) [20, 21]. BL1 and BL2 denote basal-like 1 and 2, LAR luminal androgen receptor, MSL mesenchymal stem-like and MES the Burstein mesenchymal subtype. We also calculated the *C*-index of the TNBC-19 score within each subtype in the full SCAN-B cohort. These were in-sample estimates because most of the patients belonged to the training set.

### Benchmark against established breast cancer signatures

In the SCAN-B test, TCGA and METABRIC cohorts, the TNBC-19 score was compared with the established clinical signatures PAM50 and OncotypeDX [7, 8] and eleven recently published TNBC-specific signatures spanning diverse biological programmes, from ferroptosis and cuproptosis to EMT, cancer stemness, immune infiltration and B-cell immunity [12, 14–16, 61–67]. The full panel with references is given in Table S4. Each competitor score was calculated using either its published algorithm, where available, or the first principal component (PC1) of the z-scored signature matrix. Accordingly, PAM50 and OncotypeDX were represented by gene-set proxies rather than their clinical algorithms. The published algorithms used were the coefficients reported by Chen 2022 and, for the 14-gene B-cell signature of Conte et al. [15] (the IGG module of HER2DX, hereafter IGG), the mean of the within-cohort z-scores of its available genes. Higher IGG values indicate lower risk. IGL, a locus symbol with no single gene counterpart, was excluded. As IGKC, IGLV3-25 and NTN3 are absent from the filtered SCAN-B expression matrix and IGLV3-25 from the METABRIC profile, IGG used 10 to 13 of its 14 genes. Because the sign of a principal component is arbitrary, the PC1 scores were oriented in each evaluation cohort according to the sign of their Cox coefficient, so that higher scores corresponded to a higher hazard. This post hoc step generally favours the competitors. Where a PAM50 or OncotypeDX proxy still had a *C*-index below 0.5, the results for both orientations were reported (Table S5). For the other competitors only the Cox-sign orientation is shown. A *C*-index below 0.5 therefore corresponds to 1 *− C* in the opposite orientation. Scores with a published algorithm, TNBC-19 included, kept their published direction. Comparisons in which the evaluation cohort had not been used to train any of the signatures are referred to as *independent*. Signatures trained on the evaluation cohort were flagged and interpreted with caution. Competitor signatures were restricted to the genes of the original publication present in the evaluation data, matched by symbol as described for METABRIC. Differences in *C*-index between TNBC-19 and the PAM50 and OncotypeDX proxies were tested with a paired patient bootstrap (*B* = 1,000) in each cohort, with the orientation of each proxy fixed for the full cohort. In SCAN-B test we also evaluated the nearest-centroid PAM50 risk-of-recurrence score released with the cohort, with its tumour-size term set to T0 (NCN.ROR.asT0), and a variant using each patient’s size category. Competitor significance was assessed with a log-rank test of a median split of each score.

As both IGG and TNBC-19 capture B-cell immunity, the two scores were also compared across all five validation cohorts. The comparison used the same paired bootstrap, the HR per 1-SD of each score, their Spearman correlation and a bivariable Cox model, in which likelihood-ratio tests assessed each score added to the other. IGG was not derived using any of our cohorts, although its authors had previously evaluated it in SCAN-B, TCGA and METABRIC [15]. This comparison was post hoc in all the cohorts. The resulting *p*-values are nominal and not corrected across the five cohorts.

### Clinical integration and nomogram

A Cox proportional hazards model was fitted to the full SCAN-B cohort, with the training and test sets pooled (595 complete cases). This model included the risk score standardised to one SD of the training set distribution, age, pathological T stage (T1/T2/T3+), Nottingham histological grade (3 vs. 1–2, because only eight complete-case patients had grade 1) and axillary lymph node status. Because 80% of these patients were used to derive the signature, the resulting estimates are in-sample and optimistic. Age was modelled as a natural cubic spline with 3 degrees of freedom in the survival::coxph models and as a 3-knot restricted cubic spline in the rms::cph model behind the nomogram [68]. Internal validation used *B* = 1,000 bootstrap replicates to derive optimism-corrected Somers’ *D_xy_*, *C*-index and calibration slope. This bootstrap corrects for the refitting of the Cox model, but not for the earlier derivation of the signature using the same patients. The resulting nomogram produces 3-year and 5-year OS probabilities. The added prognostic value of the signature over the clinical-only model was assessed using likelihood-ratio tests, Δ*C*-index with paired bootstrap 95% CI, integrated discrimination improvement (IDI) and the continuous net reclassification index (NRI) at 5 years with inverse-probability-of-censoring weighting. The added-value analysis was repeated externally in METABRIC, with the score built from its 18 measured signature genes. The model adjusted for age, a T category derived from tumour size (T1 *≤* 20 mm, T2 21–50 mm, T3+ *>* 50 mm), grade (3 vs. 1–2) and lymph node status, and patients with missing node counts were excluded rather than coded as node-negative.

In Wang, whose 21 events allow few covariates, the exploratory model adjusted the score for age and nodal status only. One nodal status code absent from the data dictionary (a single pN1 patient) was classified as node-positive.

### Multiple testing and reproducibility

To guard against false discovery inflation across analysis modules, a global BH correction was applied at the end of the pipeline to the pooled set of univariate tests that contribute to a reportable claim (gene screening, TF Cox in each cohort and immune gene-set Cox, a total of 17,746 tests).

The complete analysis was run using a single deterministic pipeline with all random seeds fixed and all bootstrap estimates based on *B ≥* 1,000 resamples. The software and package versions, together with the dataset release tags used at each step, were recorded at run time and are released with the analysis code, which regenerates the per-patient risk scores of every cohort from the public data. The signature genes and their coefficients are given in Table S3. Per-patient values derived from the Wang cohort are not redistributed, because the public data release does not specify a licence, and only aggregate results are reported. Reporting follows the Transparent Reporting of a multivariable prediction model for Individual Prognosis or Diagnosis (TRIPOD) guidelines and the reporting recommendations for tumour marker prognostic studies (REMARK) [17, 18].

## Results

### TNBC-19, a 19-gene signature derived from population-based SCAN-B RNA-seq

The flow of patients through discovery and validation is shown in Fig. S1. Of the 9,206 SCAN-B samples, 874 were annotated as TNBC at the original IHC review. Technical replicates were removed, genes with more than 20% zero-expression samples were excluded and the analysis was restricted to protein-coding genes, leaving 715 unique patients and 15,472 genes. Patients were randomly assigned to a training set (n = 572, 164 OS events, Kaplan–Meier 5-year event rate 23.1%) and a hold-out test set (n = 143, 32 events, 16.4%) with a fixed seed. Univariate Cox screening in the training set yielded 2,344 genes at raw *p <* 0.05 (809 at BH FDR *<* 0.10). Penalised Cox regression on the 2,344 screened genes, with *λ* at the path value whose gene count was closest to 20 (*λ* = 0.065), produced the panel FARP2, CDH17, RBM3, CD79A, CNTN3, TMIGD3, HNRNPH2, PRSS35, PLCB3, RAD9B, BICD1, GBP2, KBTBD8, HEYL, TTC39C, PTDSS2, SCUBE2, TNFAIP8L1 and ZNF229, which was frozen as the fixed signature (Methods). Age was retained as an unpenalised clinical covariate.

### Cohort composition and platform coverage

The five validation cohorts (Table 1) differ substantially in platform, endpoint and event density. TCGA-BRCA (n = 115, 18 OS events) is underpowered but complete on the signature genes (19 of 19 mapped on RNA-seq). FUSCC-TNBC (n = 357, 49 RFS events) is an independent RNA-seq cohort of Chinese patients with recurrence-free survival as the reported endpoint, again with full signature coverage. The Wang cohort (n = 92, 21 OS events) is a single-centre RNA-seq series, also complete on the signature genes and similarly underpowered, with pathologist-assessed immune infiltration. METABRIC (n = 276, 146 OS events) is the only cohort with high event density. It was profiled on the Illumina HT-12 microarray, whose expression profile contains 18 of the 19 signature genes (94.7% coverage), all except HNRNPH2.

**Table 1:**
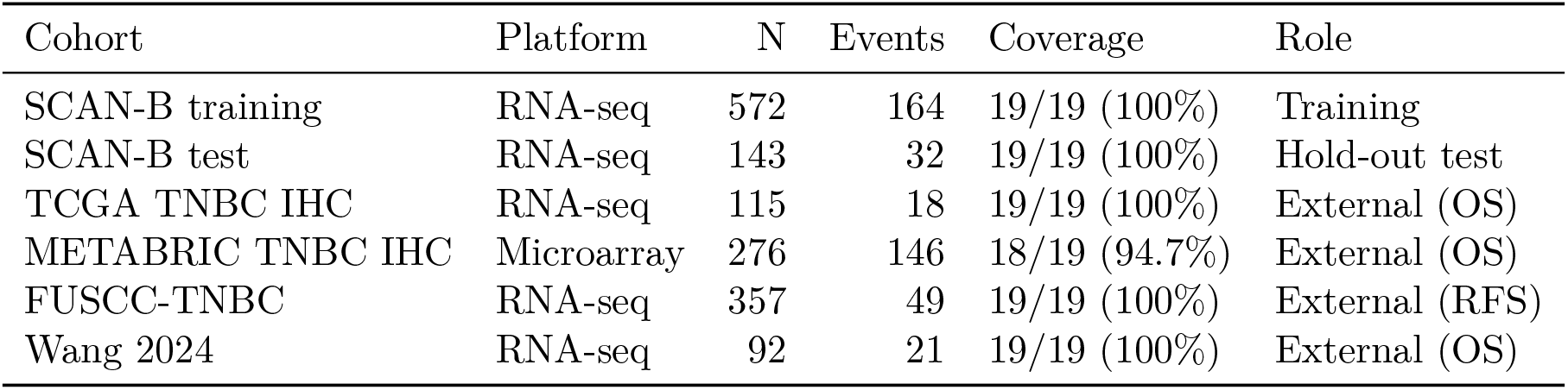
Cohort composition and signature coverage. Role refers to the use of each cohort in the analysis: the SCAN-B training fold derived the TNBC-19 signature, the SCAN-B test fold served as the hold-out confirmatory split, and TCGA, METABRIC, FUSCC and Wang were external validation cohorts (OS for TCGA, METABRIC and Wang, RFS for FUSCC). Coverage indicates the number of TNBC-19 genes present in each cohort’s expression matrix. METABRIC captures 18 of the 19 genes, because HNRNPH2 is absent from its expression profile, and all other cohorts map the full 19-gene signature. IHC denotes immunohistochemistry and RFS recurrence-free survival.

### Discrimination across cohorts

Harrell’s *C*-index and HR per 1-SD of the risk score are summarised in Table 2 and Fig. S3. The primary internal estimate was obtained by nested 10-fold cross-validation of the full SCAN-B cohort, with the complete derivation repeated within each outer training fold (Methods). The pooled out-of-fold *C*-index was 0.588 (95% CI 0.548–0.628), with a mean per-fold *C*-index of 0.596 (SD 0.069). Gene selection varied across folds: the target of exactly 20 genes was reached in only 2 of the 10 folds, while the others selected the closest count. Each fold selected 17 to 21 genes (66 distinct genes in total) and recovered 6 to 8 of the 19 frozen genes. Only CD79A, TMIGD3 and SCUBE2 were chosen in every fold. The single-split SCAN-B test, scored with the frozen panel, yielded *C* = 0.595 (0.492–0.698) and HR per 1-SD of 1.51 (1.06–2.15), *p* = 0.024, in line with the nested estimate. Both values are well below the apparent training set performance (*C* = 0.726).

**Table 2:**
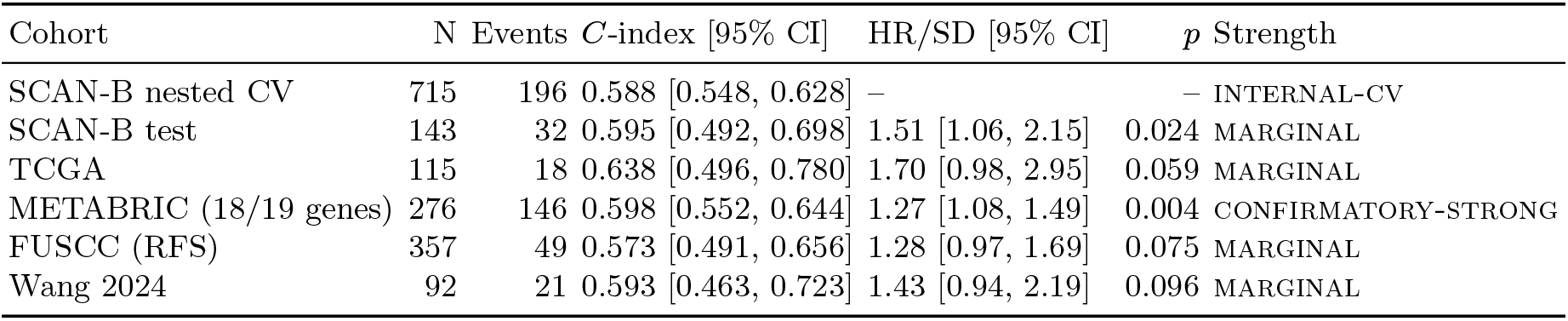
Discrimination and hazard ratios per 1-SD of the TNBC-19 risk score across cohorts. Strength classes, assigned from unrounded values, are internal-cv for the nested cross-validation (CV), confirmatory-strong for cohorts with HR per 1-SD *p <* 0.01 and lower 95% CI limit for the *C*-index above 0.55, confirmatory-moderate for HR *p <* 0.05 and lower 95% CI limit for the *C*-index above 0.50, marginal for the remaining cohorts with HR *p <* 0.10, and ns otherwise. Among the external cohorts only METABRIC, the cohort with the largest event count, reaches a confirmatory class. It meets the strong criterion with a lower *C*-index limit only 0.0015 above 0.55, so the text does not rely on that label. Its score uses 18 of the 19 genes. The nested CV estimate is based on pooled out-of-fold gene-only scores, with the whole derivation repeated in each fold. No per-1-SD hazard ratio is reported for it. The SCAN-B test hazard ratio uses the training scaling. The endpoint is OS in SCAN-B, TCGA, METABRIC and Wang and RFS in FUSCC.

| Cohort | N | Events | *C*-index [95% CI] | HR/SD [95% CI] | *p* | Strength |
|---|---|---|---|---|---|---|
| SCAN-B nested CV | 715 | 196 | 0.588 [0.548, 0.628] | – | – | INTERNAL-CV |
| SCAN-B test | 143 | 32 | 0.595 [0.492, 0.698] | 1.51 [1.06, 2.15] | 0.024 | MARGINAL |
| TCGA | 115 | 18 | 0.638 [0.496, 0.780] | 1.70 [0.98, 2.95] | 0.059 | MARGINAL |
| METABRIC (18/19 genes) | 276 | 146 | 0.598 [0.552, 0.644] | 1.27 [1.08, 1.49] | 0.004 | CONFIRMATORY-STRONG |
| FUSCC (RFS) | 357 | 49 | 0.573 [0.491, 0.656] | 1.28 [0.97, 1.69] | 0.075 | MARGINAL |
| Wang 2024 | 92 | 21 | 0.593 [0.463, 0.723] | 1.43 [0.94, 2.19] | 0.096 | MARGINAL |

Varying the derivation affected the gene set more than performance (Table S6, Fig. S4). Without screening, the same *λ* rule selected the 19 frozen genes plus TSPAN10, whereas screening at BH FDR *<* 0.10 selected 21 genes, 12 of them shared with the panel, and *λ*_min_ retained 66 genes. Refitted with age in SCAN-B training and scored in SCAN-B test, these variants gave *C* values between 0.613 and 0.660, with overlapping bootstrap intervals for the rule closest to 20 genes (0.613, 0.512–0.707) and for *λ*_min_ (0.660, 0.562–0.765). In a 10-fold cross-validation of the training set the rule closest to 20 genes discriminated at least as well as *λ*_min_ (pooled *C* 0.676 and 0.648). These *C*-indices include age and are not comparable with the gene-only estimates above. The three external RNA-seq cohorts that measure all 19 genes showed a directionally consistent effect, although their event counts were too small to confirm this (Table 2). TCGA (18 OS events) had values of *C* = 0.638 (0.496–0.780) and HR = 1.70 (0.98–2.95, *p* = 0.059). FUSCC (49 RFS events) had values of *C* = 0.573 (0.491–0.656) and HR = 1.28 (0.97–1.69, *p* = 0.075). Wang (21 OS events) had values of *C* = 0.593 (0.463–0.723) and HR = 1.43 (0.94–2.19, *p* = 0.096).

This estimate met the consistency criterion (HR above 1 with a confidence interval containing 1.41, the pooled estimate of SCAN-B test, TCGA and FUSCC), although this interval also included 1. None of the seven exploratory secondary analyses in Wang survived BH correction (Table S2). The strongest association was with invasive disease-free survival (HR 1.47, 1.07–2.02, nominal *p* = 0.018, adjusted *p* = 0.11). Fixed-effect inverse-variance pooling of SCAN-B test, TCGA, FUSCC and Wang, the four cohorts with the complete panel, gave an HR per 1-SD of 1.41 (1.18–1.70, *p <* 0.001) with no detectable heterogeneity (*I*^2^ = 0%, Cochran *Q p* = 0.79, Table S7). This pooled estimate combines three OS cohorts with the FUSCC RFS cohort, which contributes 44% of the inverse-variance weight. Restricting the analysis to the three OS cohorts gave a value of 1.52 (1.19–1.94). Including METABRIC, scored on 18 of the 19 genes, gave 1.33 (1.18–1.50, *p <* 0.001, *I*^2^ = 0%, Cochran *Q p* = 0.77), with METABRIC contributing 56% of the inverse-variance weight.

METABRIC (146 events), scored on 18 of the 19 genes, had values of *C* = 0.598 (0.552–0.644) and HR = 1.27 (1.08–1.49), *p* = 0.004. The association was statistically significant because of the larger event count, rather than a stronger effect. Its HR per 1-SD lies slightly below the range of the full panel in the four RNA-seq cohorts (1.28–1.70), and the standard error of its log HR (0.08) is about 0.6 times that of the next most precise cohort (FUSCC, 0.14).

The 7-gene subset (Methods), which accounts for 49% of the absolute coefficient weight and is dominated by CD79A and GBP2, and its complement behaved differently across cohorts (Table S7). In SCAN-B test, TCGA and FUSCC, the 7-gene subset discriminated less well than the full panel (*C* = 0.536 vs. 0.595, 0.588 vs. 0.638 and 0.538 vs. 0.573), whereas the complementary 12 genes, including TMIGD3 and SCUBE2, retained discriminatory ability (*C* = 0.620, 0.648 and 0.572). The pattern was reversed in METABRIC and Wang. In METABRIC the 7-gene subset (*C* = 0.596) discriminated as well as the 18-gene score, with which it correlated at *r* = 0.84. The remaining 11 measured genes did not discriminate (*C* = 0.530, 0.483–0.576, HR 1.06, 0.90–1.25, *p* = 0.48). In two exploratory secondary analyses in Wang, the 7-gene subset carried the signal (*C* = 0.637, HR 1.60, 1.04–2.46, nominal *p* = 0.033, adjusted *p* = 0.11) and the complement did not (*C* = 0.501, HR 1.01). Across all five cohorts the 7-gene subset gave a pooled HR per 1-SD of 1.28 (1.13–1.44) with no detectable heterogeneity (*I*^2^ = 0%). METABRIC contributed 56% of the weight. The 7-gene and 18-gene scores of METABRIC are compared side by side in Table S8. In an exploratory analysis, the Cox model was stratified by the spatial archetypes assigned by Wang et al. [32] to SCAN-B and METABRIC tumours (Table S2). In SCAN-B test, the full-panel HR per 1-SD changed very little (1.56 in the 133 mapped patients with 30 events, 1.61 after stratification). In METABRIC the HR for the 7-gene subset fell from 1.25 to 1.17 (0.95–1.42, 258 mapped patients with 136 events), so part of the METABRIC signal is shared with the archetypes. Under the strength rule METABRIC falls in a confirmatory class and SCAN-B test, TCGA, FUSCC and Wang are marginal (Table 2).

Time-dependent AUCs indicated moderate discrimination outside the training set (Fig. S5). This declined over time in SCAN-B test (0.61, 0.62 and 0.53 at 3, 5 and 10 years) and in TCGA (0.64 and 0.57 at 3 and 5 years, with no 10-year estimate because of short follow-up). In METABRIC, this was stable (0.63, 0.66 and 0.64). The apparent values in SCAN-B training (0.79 to 0.73) are in-sample estimates. Kaplan–Meier curves by risk quartile separated significantly in the training cohort, an in-sample display, and in METABRIC (four-group log-rank *p <* 0.001 in both, Fig. 1A and Fig. S6), although in METABRIC the second quartile had better outcomes than the first. Separation in SCAN-B test and TCGA did not reach significance (*p* = 0.23 and *p* = 0.35), whereas the continuous HR per 1-SD reached significance in SCAN-B test, consistent with the loss of information caused by categorisation.

**Figure 1:**
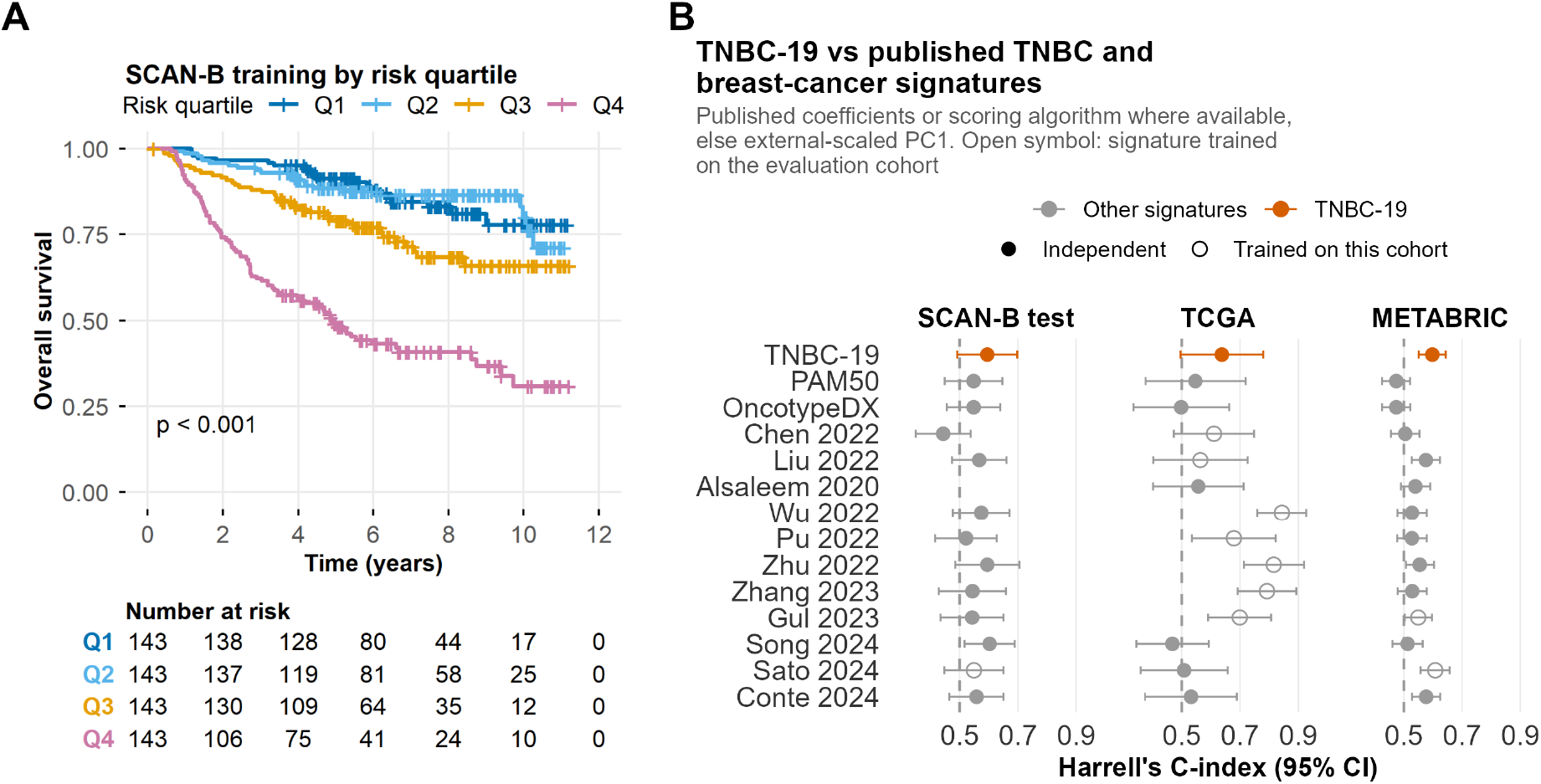
Discrimination and head-to-head benchmark. (A) Kaplan–Meier overall survival by risk quartile in the SCAN-B training cohort, an apparent (in-sample) display of the derivation data (four-group log-rank *p <* 0.001). SCAN-B test, TCGA and METABRIC are shown in Fig. S6. (B) Harrell’s *C*-index (95% CI) of the TNBC-19 score against PAM50, OncotypeDX and the eleven recently published TNBC-specific signatures across SCAN-B test, TCGA and METABRIC. Published scoring algorithms were used where available (coefficients for Chen 2022, the mean of the standardised genes for the B-cell signature of Conte 2024). For the remaining signatures, scores were derived from externally scaled PC1. PAM50 and OncotypeDX are therefore gene-set proxies. PC1 scores are oriented post hoc in each cohort by the sign of their Cox coefficient, so that higher values carry higher hazard. Where that orientation leaves a proxy below 0.5, its most favourable orientation is used in the paired comparison (Table S5). In METABRIC, TNBC-19 is scored on 18 of its 19 genes (HNRNPH2 is absent from the profile). Filled symbols are independent comparisons and open symbols mark signatures trained on the evaluation cohort. A signature is absent from a cohort in which fewer than two of its genes were measurable. PAM50 and OncotypeDX do not reach significance in any of the three cohorts. Gene counts and references of the eleven TNBC-specific signatures are given in Table S4, and the gene counts of PAM50 and OncotypeDX in Table S10. Alt text: Panel A shows four Kaplan–Meier overall survival curves, one per risk quartile of the SCAN-B training cohort, over 12 years of follow-up, with a number-at-risk table below. The top quartile falls steeply to about 0.3, while the other three quartiles stay between about 0.65 and 0.8. Panel B is a forest plot of Harrell’s C-index with 95% confidence intervals, with one row per signature (TNBC-19, PAM50, OncotypeDX and eleven published TNBC signatures) and one column per cohort (SCAN-B test, TCGA and METABRIC), against a dashed reference line at 0.5. TNBC-19 is drawn in orange and the other signatures in grey. Open symbols, which mark signatures trained on the evaluation cohort, reach the highest values, mostly in TCGA.

### Time dependence of the prognostic effect

Prompted by the violation of proportional hazards in METABRIC, we examined whether the effect of the score was constant over time. During the first five years, HRs per 1-SD lay between 1.47 and 1.61 in SCAN-B test, TCGA and METABRIC, and were 1.27 in both the FUSCC RFS and Wang cohorts (Figs. 2 and S7, Table S9):

- SCAN-B test: HR_0_*_−_*_5_*_y_* = 1.61 (1.07–2.43), HR_5_*_y_*_+_ = 1.24 (0.61–2.49, 9 late events, not interpretable).
- TCGA: HR_0_*_−_*_5_*_y_* = 1.51 (0.85–2.70), HR_5_*_y_*_+_ = 5.18 (0.44–60.87, 3 late events, not interpretable).
- METABRIC: HR_0_*_−_*_5_*_y_* = 1.47 (1.20–1.79), HR_5_*_y_*_+_ = 0.94 (0.71–1.26, 54 late events).
- FUSCC (RFS): HR_0_*_−_*_5_*_y_* = 1.27 (0.96–1.68), HR_5_*_y_*_+_ = 2.04 (0.21–19.99, 1 late event, not interpretable).
- Wang: HR_0_*_−_*_5_*_y_* = 1.27 (0.72–2.24), HR_5_*_y_*_+_ = 1.69 (0.88–3.24, 10 late events).

**Figure 2:**
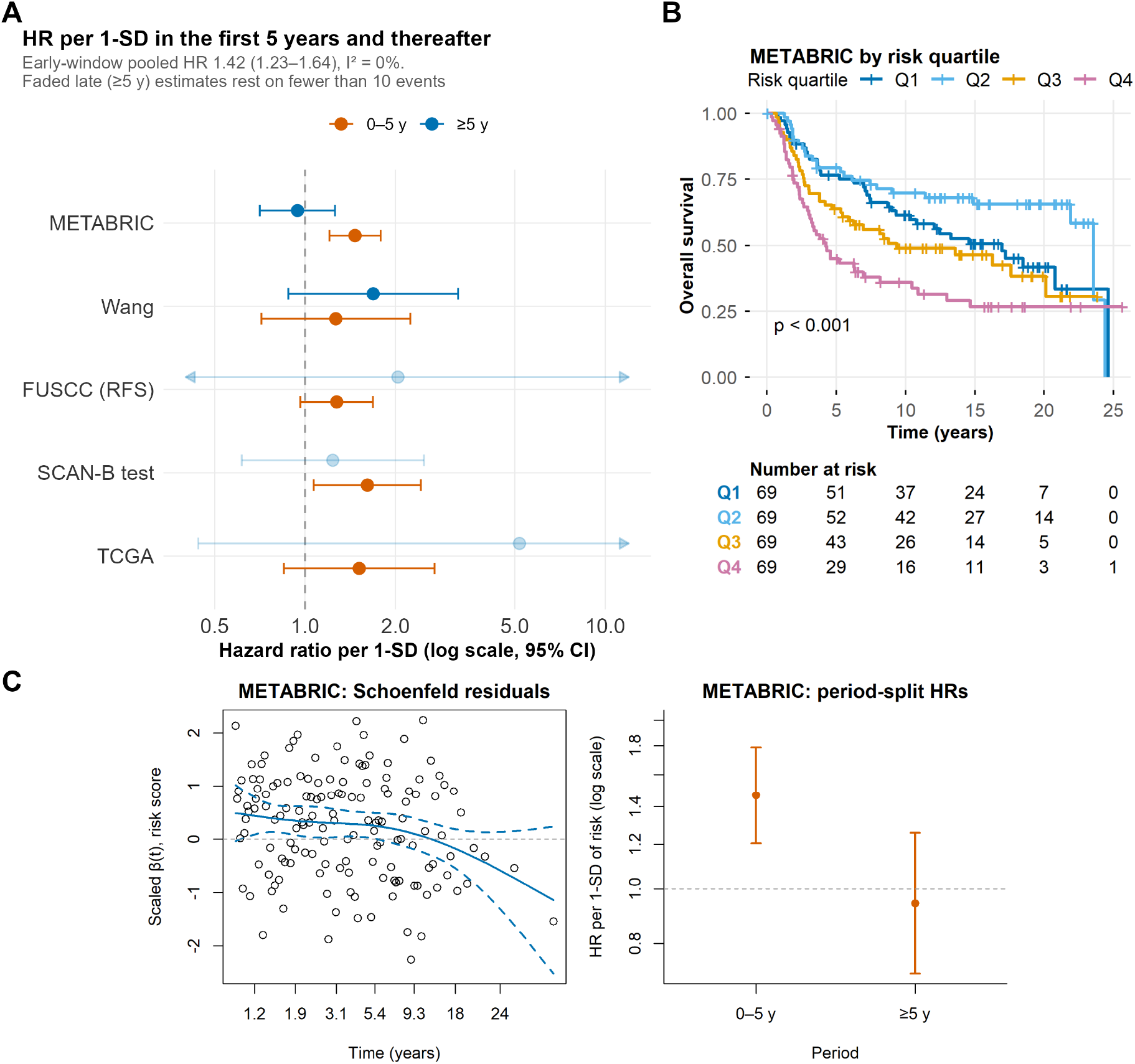
Prognostic effect of the TNBC-19 risk score during and after the first five years following diagnosis. (A) Period-split Cox hazard ratios per 1-SD of the risk score for the 0–5 year and *≥* 5 year intervals in each cohort (log scale, 95% CI). Late-window estimates resting on fewer than 10 late events (9 in SCAN-B test, 3 in TCGA and 1 in FUSCC) are faded, and intervals extending beyond the axis are truncated with an arrow. Only METABRIC (54 late events, 18 of the 19 genes) and Wang (10 late events, full panel) meet that threshold. Their point estimates diverge, but the Wang interval includes the METABRIC estimate and the difference is not significant (*p* = 0.11). A fixed-effect meta-analysis of the five early-window hazard ratios gives a pooled HR of 1.42 (1.23–1.64) with no detectable heterogeneity (Cochran *Q p* = 0.87, *I*^2^ = 0%). (B) Kaplan–Meier overall survival by risk quartile in METABRIC (four-group log-rank *p <* 0.001), with the steepest early decline in the top quartile. (C) Scaled Schoenfeld residual *β*(*t*) for the risk score in METABRIC, declining over follow-up and crossing zero only after more than a decade, where few events remain and the confidence band includes zero, with the period-split hazard ratios that quantify the early-window effect. Alt text: Panel A is a forest plot of hazard ratios per standard deviation of the risk score on a log scale, with an early-window (first five years, orange) and a late-window (after five years, blue) estimate for each of METABRIC, Wang, FUSCC, SCAN-B test and TCGA. All early-window estimates lie above 1. Late-window estimates with fewer than 10 events are faded and have very wide intervals, and the METABRIC late estimate lies just below 1. Panel B shows Kaplan–Meier overall survival curves by risk quartile in METABRIC over 25 years, with the top quartile falling fastest in the first years. Panel C shows, for METABRIC, the scaled Schoenfeld residuals of the risk score over time with a smoothed curve that declines after about ten years, and next to it the hazard ratios for the first five years (about 1.5) and thereafter (about 0.9).

The early-window effect was significant in SCAN-B test (*p*_0*−*5_*_y_* = 0.023) and METABRIC (*p*_0*−*5_*_y_ <* 0.001) and directionally consistent in TCGA, FUSCC and Wang. Fixed-effect meta-analysis of the five 0–5 year hazard ratios showed no detectable between-cohort heterogeneity (Cochran *Q p* = 0.87, *I*^2^ = 0%), with a pooled HR per 1-SD of 1.42 (1.23–1.64). The analysis combines the full panel in four cohorts with the 18-gene score in METABRIC, and OS with RFS in FUSCC.

The early-window HR did not exceed the whole-follow-up HR in TCGA (1.51 vs. 1.70), FUSCC (1.27 vs. 1.28) or Wang (1.27 vs. 1.43), so an early concentration of the effect can only be assessed in cohorts with sufficient late events. Only two cohorts had at least 10 late events, and their point estimates diverged. In METABRIC the late-window HR was 0.94 (0.71–1.26) compared with 1.47 in the early window, although its confidence interval does not exclude a modest residual effect. In Wang, with the full panel, the late-window HR was 1.69 (0.88–3.24) compared with 1.27 in the early window, and the proportional hazards test showed no violation (*p* = 0.35). The Wang interval included the METABRIC estimate, and the difference between the two late-window hazard ratios was not significant (*p* = 0.11). In SCAN-B test, with 9 late events, the late-window HR of 1.24 was compatible both with no residual effect and with the early-window effect, and TCGA and FUSCC had three or fewer late events. The attenuation was therefore observed only in METABRIC, where it appeared with both the 18-gene score and the 7-gene subset (late-window HR 0.94 and 0.95, Table S8). It was not reproduced in Wang, the only other cohort with sufficient late events to assess it, although the Wang estimate rests on only 10 late events. Two further analyses in METABRIC support the attenuation there. Schoenfeld residual testing [53] detected a global violation of the proportional hazards assumption (*χ*^2^ = 5.64, *p* = 0.018), and a time-varying coefficient Cox model with a risk *×* log(*t*) interaction quantified the attenuation (coefficient = *−*0.22, *p* = 0.015): each unit increase in log(*t*) multiplies the hazard ratio of the risk score by 0.80. Both test the same departure from proportionality. The remaining cohorts showed no evidence of non-proportionality, but with so few late events these tests had little power. A 5-year landmark analysis (n = 175 patients event-free at five years, 54 subsequent events) reproduced the late-period estimate exactly (HR = 0.94), as expected, because it uses the same risk sets. Together these findings indicate a consistent effect in the first five years after diagnosis. Whether or not this attenuates thereafter remains unresolved.

### Calibration, clinical utility and nomogram

In SCAN-B training, an in-sample check, predicted and observed 5-year event probabilities aligned closely. In METABRIC the observed 5-year mortality exceeded the predicted value in every risk group, consistent with its higher baseline hazard, whereas TCGA was noisy because of sparse events (Figs. 3 and S8). Re-estimating the baseline hazard and the slope in each external cohort partly corrected this miscalibration (Fig. S8). The IBS in SCAN-B training decreased from 0.098 (covariate-free Kaplan–Meier reference) to 0.084 (signature) at 5 years. In SCAN-B test, the signature did not improve on the same reference (IBS 0.064 for the signature vs. 0.062, Fig. S9), consistent with the moderate per-SD effect on a small test set. Decision curve analysis showed positive net benefit for the signature over the treat-all and treat-none strategies across a threshold-probability range of approximately 15% to 30% in the test set (Fig. S10), consistent with the modest incremental value over unconditional strategies in that cohort.

**Figure 3:**
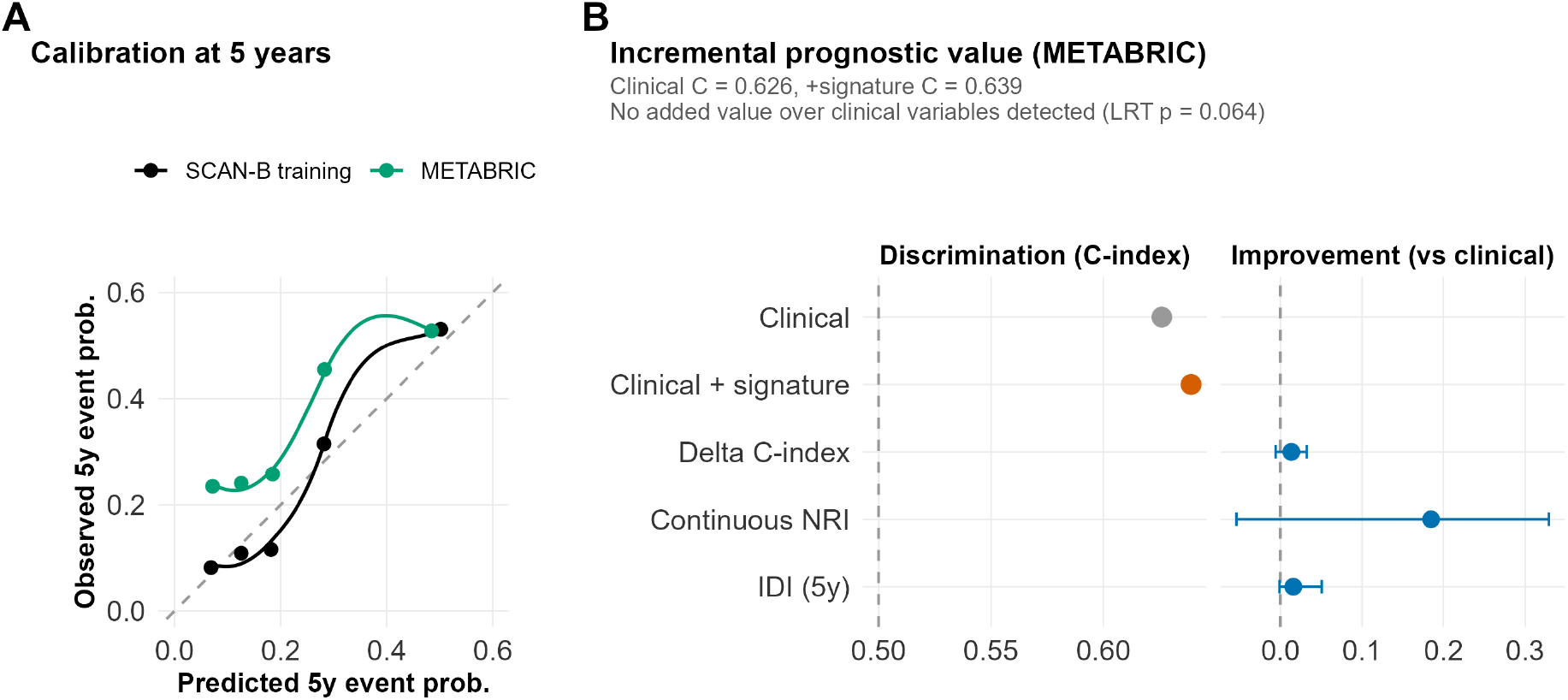
Calibration and incremental clinical value. (A) Observed versus predicted 5-year event probability in SCAN-B training (in-sample) and METABRIC, where observed mortality exceeds the prediction in every risk group. Patients were grouped into quintiles of predicted risk, and observed probabilities were estimated using Kaplan–Meier. A locally weighted smoother is drawn through the estimates, with the dashed line indicating perfect calibration. (B) Incremental prognostic value over a clinical-only model in METABRIC (262 complete cases, 139 events, score built from 18 of the 19 genes). The *C*-index is 0.626 for the clinical model (age, tumour-size T category, grade and nodal status) and 0.639 with the signature added. Δ*C*-index (from unrounded values), continuous NRI and IDI at 5 years are shown with their 95% confidence intervals. Both models were fitted in METABRIC, so these are apparent estimates and the likelihood-ratio test is the primary inference. It detected no added value over the clinical variables (*p* = 0.064). Decision curve analysis is shown in Fig. S10. Alt text: Panel A is a calibration plot of observed against predicted five-year event probability, with five points per cohort joined by smoothed curves and a dashed diagonal for perfect calibration. SCAN-B training points lie close to the diagonal, whereas METABRIC points lie above it, most clearly at low predicted risk. Panel B shows the C-index of the clinical model (0.626) and of the clinical model plus the signature (0.639) and, on a separate axis, the difference in C-index, the continuous net reclassification index and the integrated discrimination improvement with their 95% confidence intervals, all of which reach or cross zero.

In a multivariable Cox model fitted to the full SCAN-B cohort (training and test sets pooled, 595 complete cases, 168 events), the adjusted HR per 1-SD of the risk score, standardised to the training SD, was 2.12 (1.79–2.50). T3+ stage and nodal status were also associated with OS (Fig. 4A), as was age (spline terms not shown). Because 80% of these patients were used to derive the signature, this estimate and the derived nomogram (optimism-corrected *C* = 0.779, calibration slope 0.96 after *B* = 1,000 bootstrap replicates, Fig. 4B) are in-sample and optimistic. Grade 3 had an adjusted HR below 1 (0.64, 0.42–0.98), whereas its HR was close to 1 in the clinical-only model (1.11, 0.74–1.68). Grade 3 tumours carried higher scores than grade 1–2 tumours, so when a strongly prognostic score correlated with grade is included in the model, a grade term with little marginal prognostic value is pushed below 1. Fitting the score in most of these patients inflates its coefficient (HR 2.12 here vs. 1.51 in the hold-out) and magnifies this shift. The reversal therefore reflects adjustment for a correlated and partly overfitted score, not a protective effect of high grade. The in-sample reclassification metrics at 5 years were Δ*C* = 0.060 (0.028–0.093), continuous NRI 0.359 (0.250–0.462) and IDI 0.109 (0.065–0.159).

**Figure 4:**
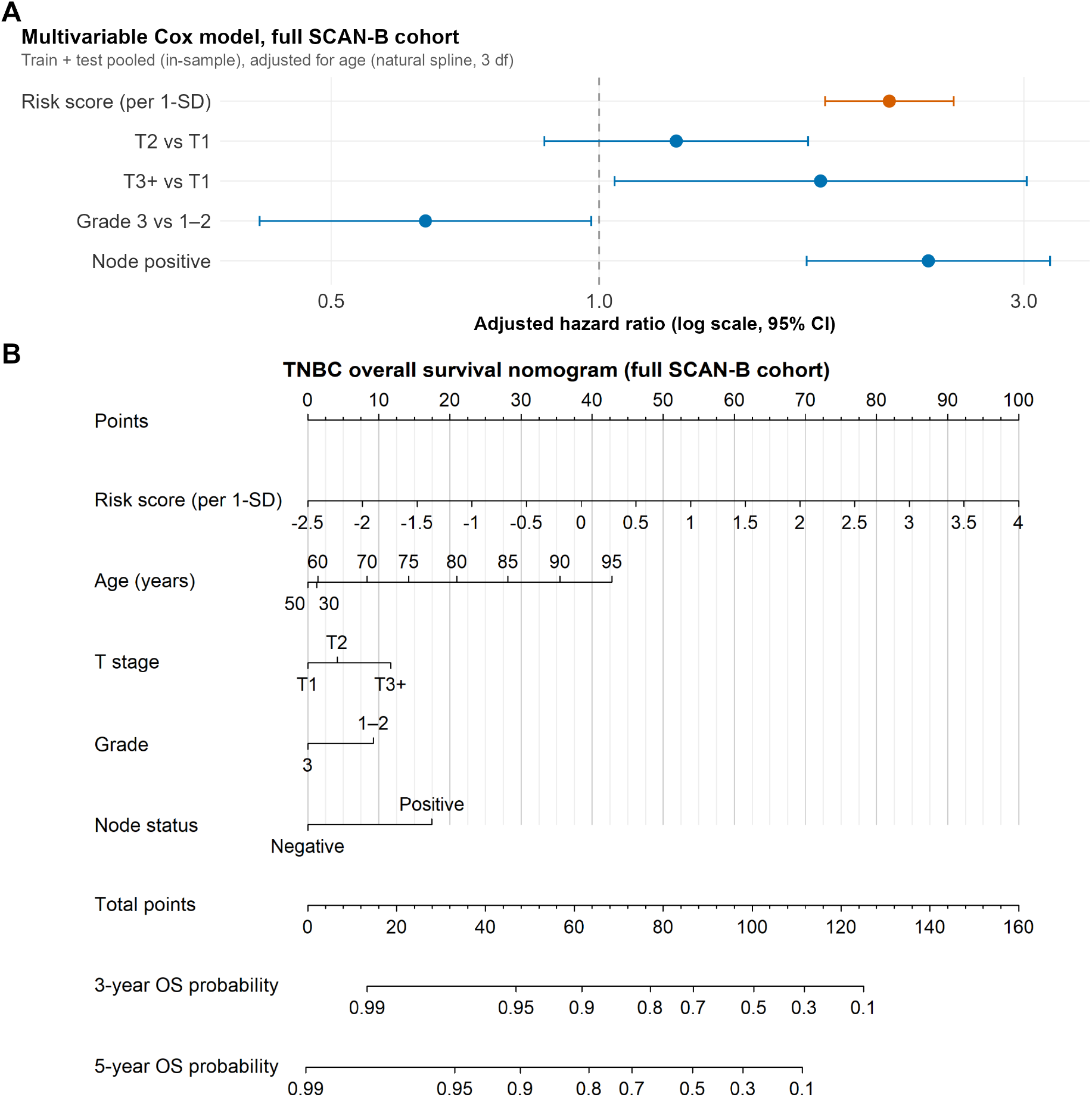
Clinical integration of the risk score in the full SCAN-B cohort. (A) Multivariable Cox model fitted to the pooled training and test sets (595 complete cases, 168 events). These estimates are in-sample, because 80% of the patients were used to derive the signature. Age is modelled as a natural cubic spline with 3 degrees of freedom. The risk score (per 1-SD of the training distribution) has an adjusted hazard ratio of 2.12 (95% CI 1.79–2.50), and T3+ stage and lymph node status are also associated with OS, as is age (spline terms not shown). The adjusted hazard ratio for grade 3 versus 1–2 falls below 1 because high-grade tumours carry higher scores but had no worse survival in the clinical-only model, a shift magnified by in-sample fitting of the score and not a protective effect of grade. (B) Nomogram combining the risk score with the clinical covariates to read 3-year and 5-year overall survival probabilities, from the corresponding in-sample model fitted with rms::cph (age as a 3-knot restricted cubic spline). Because the model is fitted in-sample, the points assigned to the risk score are optimistic. Alt text: Panel A is a forest plot of adjusted hazard ratios on a log scale from the multivariable Cox model in the full SCAN-B cohort, for the risk score per standard deviation, T2 and T3 or higher versus T1, grade 3 versus grades 1 and 2, and positive nodes. The risk score has the largest hazard ratio, about 2, and grade 3 lies below 1. Panel B is a nomogram with point scales for the risk score, age, T stage, grade and nodal status, a total-points scale and the corresponding three-year and five-year overall survival probabilities.

METABRIC, where the score was calculated on 18 of the 19 genes, provided the external test of added value. A clinical-only model including age, a T category derived from tumour size, grade and nodal status (262 complete cases, 139 events) reached *C* = 0.626, and adding the score gave 0.639 (HR per 1-SD 1.19, 0.99–1.42, Δ*C* = 0.013, 95% CI *−*0.006 to 0.032). At 5 years, the continuous NRI was 0.185 (*−*0.054 to 0.329) and the IDI was 0.016 (*−*0.001 to 0.051, Fig. 3B). Although the score is external to METABRIC, both Cox models were fitted in that cohort, so Δ*C*, NRI and IDI are apparent estimates of the one-parameter addition and the likelihood-ratio test is the primary inference. It detected no added value over the clinical variables (*p* = 0.064). In Wang, whose 21 events allowed only an exploratory model adjusted for age and nodal status, the adjusted HR per 1-SD was 1.34 (0.91–1.97). Added value over clinical variables was not assessed in this cohort. In the full SCAN-B cohort (673 patients, 180 events, in-sample), there was no evidence that the association between the score and OS differed by receipt of chemotherapy (adjuvant or neoadjuvant, interaction likelihood-ratio *p* = 0.48, Fig. S11). Chemotherapy was not randomised and more often omitted in older patients, so this analysis addresses heterogeneity of the prognostic effect, not predictive value.

### Head-to-head comparison with established breast-cancer signatures

PAM50 and OncotypeDX were represented by the first principal component of their gene expression, not by their clinical algorithms (Methods). Neither proxy was statistically significant in any of the three benchmark cohorts (Fig. 1B, Table S10), consistent with their design for mixed-subtype or ER+ breast cancers [6, 11]. With PC1 oriented according to its Cox coefficient, PAM50 and OncotypeDX reached *C* = 0.548 (both) in SCAN-B test, 0.547 and 0.498 in TCGA, and 0.474 (both) in METABRIC. The most favourable orientation gave 0.502 for OncotypeDX in TCGA and 0.526 (both) in METABRIC (Table S5). TNBC-19 had higher point estimates in all three cohorts. However, paired bootstrap comparisons of *C* were not significant in SCAN-B test (Δ*C* = 0.047 against both proxies, 95% CIs *−*0.067 to 0.158 and *−*0.047 to 0.140) or in TCGA (Δ*C* = 0.090, *−*0.143 to 0.329, against PAM50 and 0.136, *−*0.105 to 0.366, against the favourably oriented OncotypeDX proxy). The differences were significant only in METABRIC, the cohort with most events, where TNBC-19 was scored on 18 of its 19 genes (Δ*C* = 0.071 and 0.072 against the favourably oriented proxies, 95% CIs 0.024 to 0.122 and 0.022 to 0.123, Table S5). The nearest-centroid PAM50 risk-of-recurrence score released with SCAN-B, with its tumour-size term set to T0, reached *C* = 0.530 (0.437–0.623) in the test set, and its difference from TNBC-19 was not significant (Δ*C* = 0.065, *−*0.066 to 0.193). A variant using each patient’s size category gave *C* = 0.556 in the 133 patients with known size. Across the eleven recently published TNBC-specific signatures (Table S4), independent comparisons yielded *C* values between 0.444 and 0.603. Three competitors reached significance, all in METABRIC: Liu 2022 [62] (*C* = 0.576, *p* = 0.002), IGG (*C* = 0.577, *p* = 0.048) and Wu 2022 (*C* = 0.528, *p* = 0.012). Using its published coefficients, TNBC-19 was comparable in SCAN-B test, where the best competitor reached *C* = 0.603, and numerically higher in METABRIC (0.598) and TCGA. When all the signatures, including TNBC-19, were scored using PC1, TNBC-19 reached *C* = 0.574 in METABRIC, below IGG (0.582) and Liu 2022 (0.576), with overlapping confidence intervals (Table S10). Among the TNBC-specific signatures, paired tests were run only for IGG, the closest to TNBC-19 in content (below). Competitors trained on the evaluation cohort had higher apparent values (Wu 2022 ferroptosis [12] *C* = 0.844 in TCGA, Sato 2024 [66] *C* = 0.608 in METABRIC), but these are flagged because the signatures were trained on the evaluation cohort. Independent comparisons, in which the evaluation cohort was not used to train any of the signatures, are summarised in Table S10 for PAM50 and OncotypeDX and in Table S4 for the TNBC-specific signatures.

IGG shares CD79A, the gene with the largest coefficient in TNBC-19. In SCAN-B it was scored on 10 of its 14 genes, because the release lacks IGKC and IGLV3-25, IGL was excluded and NTN3 did not pass the zero-expression filter. The two scores were moderately to strongly correlated (Spearman *ρ* between *−*0.57 and *−*0.69 in the RNA-seq cohorts and *−*0.73 in METABRIC, negative because higher IGG values indicate lower risk, Table S11). All the comparisons below are post hoc and their *p*-values nominal.

TNBC-19 had a higher *C*-index than IGG in SCAN-B test (0.595 vs. 0.558), TCGA (0.638 vs. 0.532), METABRIC (0.598 vs. 0.577) and FUSCC (0.573 vs. 0.508). The paired difference reached nominal significance in TCGA (Δ*C* = 0.106, 95% CI 0.012–0.205) and in FUSCC (Δ*C* = 0.065, 0.005–0.133). In Wang, the order was reversed (0.593 vs. 0.647, Δ*C* = *−*0.055, *−*0.173 to 0.057), and only IGG was associated with OS (HR per 1-SD 1.60, 1.06–2.41, *p* = 0.025, against 1.43, *p* = 0.096, for TNBC-19). FUSCC and Wang were the only cohorts in which IGG had not previously been evaluated. In bivariable models TNBC-19 added nominally significant prognostic information to IGG in SCAN-B test, TCGA and FUSCC (likelihood-ratio *p* = 0.036, 0.024 and 0.036). This was not observed in METABRIC (*p* = 0.18) or Wang (*p* = 0.67). IGG added no significant information to TNBC-19 in any cohort (*p ≥* 0.13).

### Biological axis underlying the signature

Four lines of evidence suggest that the risk score primarily reflects an immune-infiltration axis. First, transcription factor activity inferred using ULM with the CollecTRI regulon identified 56 TFs associated with OS in SCAN-B at BH FDR *<* 0.05. The adverse direction comprised only ten regulators, led by POU4F1 (HR = 1.99) and the metabolic coactivator PPARGC1A (HR = 1.94). In contrast, the protective set was dominated by interferon and lymphocyte regulators: the strongest by *p*-value include HBP1, IRF1, IRF2, IRF4, IRF7, IRF9, RUNX1, RUNX3, CREB3, STAT5A and the B-cell coactivator POU2AF1 (Fig. S12). The activities of these protective regulators also negatively correlated with the risk score (IRF4 *ρ* = *−*0.50, RUNX1 *−*0.47, RUNX3 *−*0.45, CIITA *−*0.43, IRF1 *−*0.42, STAT1 *−*0.37). The adverse pole was also associated with a proliferation programme: the activities of the E2F family (E2F1–E2F5, Spearman *ρ* 0.35–0.41) and of EZH2 (*ρ* = 0.42) correlated positively with the risk score, whereas associations with classical epithelial–mesenchymal regulators were weak or absent (ZEB2 *ρ* = 0.22, ZEB1 0.13, TWIST1, SNAI1 and SNAI2 *|ρ| <* 0.06). We then identified the significant TFs in SCAN-B (BH FDR *<* 0.05) whose association had the same direction and nominal significance, *p <* 0.05, in METABRIC. This direction-concordant set comprised 30 regulators spanning interferon signalling (IRF1, IRF2, IRF4, STAT1), antigen presentation (CIITA, RFX5, RFXANK), NF-*κ*B (NFKB1, RELA, RELB) and lymphocyte identity (TBX21, RUNX1, RUNX3, BATF, NFATC2, POU2AF1, Fig. S13). The replication was nominal. None of the 30 survived BH correction within METABRIC (lowest adjusted *p* = 0.11), and the set did not replicate in TCGA: none survived BH correction (lowest adjusted *p* = 0.79), 15 of the 30 had the same direction as in SCAN-B, as expected by chance, and the only one with nominal *p <* 0.05, MAX (HR 0.30, *p* = 0.014), had the same direction. Second, in SCAN-B, the risk score was negatively correlated with all ten immune gene sets at FDR *<* 0.05, most strongly with B cells (*ρ* = *−*0.67), general TILs (*ρ* = *−*0.60) and cytotoxic cells (*ρ* = *−*0.44) (Fig. 5A). Third, when patients were classified into Lehmann and Burstein TNBC subtypes using a signed z-score marker classifier, the lowest risk scores corresponded to the immune-active subtypes (Lehmann IM, Burstein BLIA). The highest scores corresponded to the immune-suppressed Burstein BLIS subtype and, in the Lehmann classification, to BL1 followed by M (Fig. 5B). Of the mesenchymal-type subtypes, only Lehmann M lay at the high-risk end, whereas Lehmann MSL had the second-lowest median score and Burstein MES a negative median score. Together with the weak association of classical EMT regulators, this suggests that the gradient is more closely associated with immune activity and proliferation than with a mesenchymal programme. Fourth, in exploratory analyses of the Wang cohort, the score correlated negatively with pathologist-assessed stromal TILs (n = 91, *ρ* = *−*0.44, 95% CI *−*0.60 to *−*0.25) and with CD20 and CD3 (n = 87, *ρ* = *−*0.43 and *−*0.38). It also correlated negatively with the TLS signature reported by Wang et al. [32] (n = 92, *ρ* = *−*0.67), and this association persisted without CD79A (*ρ* = *−*0.66). Across the TIME classes the median score was lowest in fully inflamed and highest in immune-desert tumours (Kruskal–Wallis *p* = 0.002), and it also differed across the molecular subtypes (*p* = 0.019) and the spatial archetypes (*p <* 0.001) provided with the series (Table S2).

**Figure 5:**
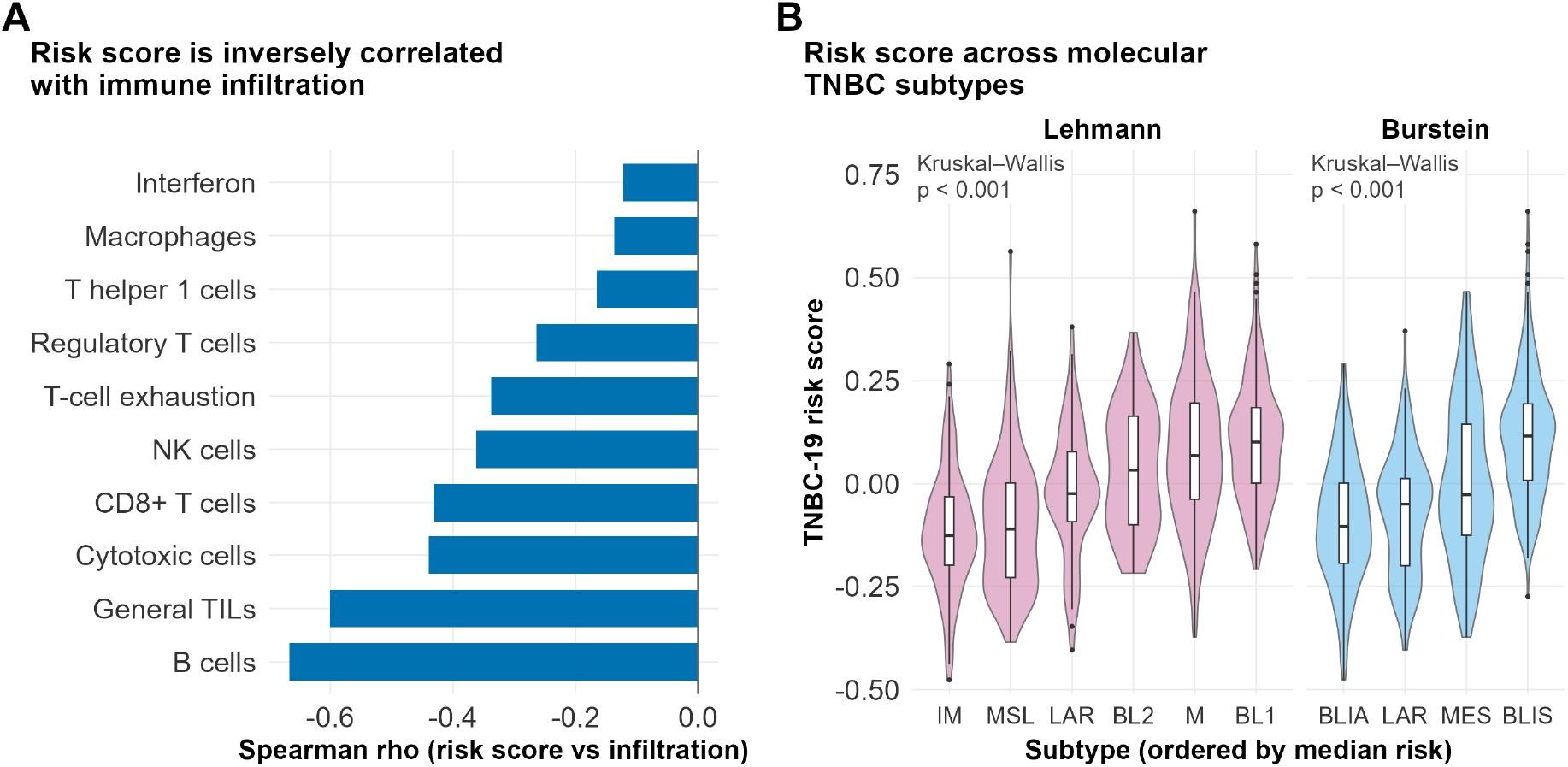
The risk score tracks an immune-infiltration axis. (A) Spearman correlation between the TNBC-19 risk score and the ten immune gene sets in SCAN-B, all negative and at BH FDR *<* 0.05. (B) Distribution of the risk score across Lehmann and Burstein molecular TNBC subtypes ordered by median risk, with the immune-active subtypes (IM, BLIA) at the low-risk end and Burstein BLIS, Lehmann BL1 and Lehmann M at the high-risk end (Kruskal–Wallis *p <* 0.001 in both classifications). Alt text: Panel A is a horizontal bar chart of Spearman correlations between the risk score and ten immune gene sets in SCAN-B. All bars are negative, from about *−*0.1 for interferon to about *−*0.67 for B cells. Panel B shows violin and box plots of the risk score across the Lehmann subtypes (IM, MSL, LAR, BL2, M and BL1) and the Burstein subtypes (BLIA, LAR, MES and BLIS), ordered by median risk, with the immune-active subtypes IM and BLIA lowest.

In each of the ten Lehmann and Burstein subtypes in the full SCAN-B cohort, the lower 95% confidence limit of Harrell’s *C*-index exceeded 0.5 (Fig. S14, Table S12). Estimates ranged from 0.634 (MSL) to 0.788 (M) across the Lehmann subtypes and from 0.677 to 0.709 across the Burstein subtypes. These are in-sample estimates, because 572 of the 715 patients belonged to the training set from which the signature was derived, so they are optimistic in absolute terms. The results are compatible with the score ranking patients within subtypes, rather than merely separating subtypes, but they cannot establish this, because the overall *C* falls from 0.726 in training to 0.595 in the hold-out. In the 143-patient test set, there were too few events within each subtype to assess subtype-specific performance.

### Robustness of the per-cohort standardisation and global multiple-testing context

Fig. S2 illustrates the effect of z-scoring within each cohort rather than applying a joint batch-correction method. On the 18 signature genes measured in SCAN-B test, TCGA and METABRIC, cohort identity explained 99% of the variance in PC1 on the native expression scales (log2 FPKM for RNA-seq, released microarray values for METABRIC). After per-cohort z-scoring, cohort identity explained none of the variance in either PC1 or the second principal component (PC2), by construction. The weak association between raw PC1 and OS events (*R*^2^ = 0.12) fell to *R*^2^ = 0.006, consistent with this association reflecting differences in event rates between cohorts rather than within-cohort biology. Per-cohort z-scoring therefore removes between-cohort differences in the location and scale of each gene, which dominate the raw data. It cannot remove platform differences in how genes relate to one another, and it assumes a comparable case mix across cohorts.

A final aggregate view of the multiple-testing context pools the 17,746 univariate Cox tests contributing to the reported findings (gene screening, TF Cox per cohort, immune gene-set Cox, Table S13). Under global BH at *α* = 0.05, 542 tests were retained, and at *α* = 0.10, 907. The Bonferroni correction at *α* = 0.05 retained only 17. Of the 56 SCAN-B TF associations, 39 survived the global BH at *α* = 0.05 and all 56 at *α* = 0.10. Eleven of the 30 direction-concordant TFs, including NFKB1, RELA, RELB and RFXANK, reached only the 0.10 level.

## Discussion

We derived a 19-gene LASSO-Cox signature of overall survival in the population-based SCAN-B TNBC cohort and evaluated it in four independent external datasets spanning two platforms (RNA-seq and microarray), three continents (Europe, North America and Asia) and two endpoints (overall and recurrence-free survival). Discrimination was modest. A nested cross-validation that repeated the full derivation gave *C* = 0.588 (95% CI 0.548–0.628), and the frozen score had *C* values of between 0.573 and 0.638 in the hold-out and external cohorts (18 of the 19 genes in METABRIC). The full panel was directionally consistent in every RNA-seq cohort, with a pooled HR per 1-SD of 1.41 across the four cohorts with all 19 genes (1.52 across the three OS cohorts). In METABRIC, scored on 18 of the 19 genes, the HR per 1-SD was 1.27 (1.08–1.49), and pooling all five cohorts gave 1.33 (1.18–1.50), with METABRIC contributing 56% of the weight. The cohort of Wang et al. [32], analysed as supporting evidence, met the consistency criterion with a marginal estimate (HR per 1-SD 1.43, 0.94–2.19, *p* = 0.096). The main time-dependent finding was an HR above 1 in every cohort during the first five years after diagnosis, which was statistically significant in SCAN-B test and METABRIC, with no detectable heterogeneity. This coincides with the period when TNBC recurrence risk is known to peak [3]. In the 0–5 year interval, the hazard ratio per 1-SD lay between 1.47 and 1.61 in SCAN-B test, TCGA and METABRIC and was 1.27 in FUSCC and Wang. Whether or not the effect attenuates after five years remains unresolved. The late hazard ratio was 0.94 (0.71–1.26) in METABRIC and 1.69 (0.88–3.24) in Wang, the two cohorts with at least 10 late events, but the difference between them was not significant (*p* = 0.11). Across biological layers, the score captured a coherent immune-infiltration axis. The score correlated negatively with every immune gene set (strongest for B cells, *ρ* = *−*0.67), with the activity of an interferon and lymphocyte transcription factor programme (IRF1, IRF4, RUNX1, RUNX3, STAT1, CIITA) and, in Wang, with pathologist-assessed stromal TILs (*ρ* = *−*0.44). It also separated the low-risk immune-active subtypes (Burstein BLIA, Lehmann IM) from the high-risk Burstein BLIS and Lehmann BL1 and M subtypes.

The biology is not new. The same immune contrast has been described at the transcriptomic level by the Lehmann [20] and Burstein [21] classifications, at the histopathological level by the percentage of TILs in adjuvant and neoadjuvant cohorts [22, 23], and at the spatial level by subtypes defined by CD8^+^ T-cell localisation, which have already been inferred from bulk expression data through transcriptomic surrogates [24]. This work, therefore, has not identified a new biological axis nor provided its first transcriptomic read-out. Rather, it provides a continuous score with published coefficients, evaluated in the SCAN-B hold-out and four external cohorts across two platforms (the full panel on RNA-seq and 18 of its 19 genes on microarray) with overall survival as the primary endpoint. Those earlier surrogates are categorical classifiers validated on recurrence-free survival in a single external cohort. The score can be applied to RNA-seq and microarray data by standardising each gene within a reference set of samples from the same platform. It provides a summary value that is interpretable in a Cox model together with other clinical variables, although absolute risks still require recalibration in each setting. The way the prognostic information is divided between the components of the score remains unresolved. The 7-gene subset, whose weight is dominated by CD79A and GBP2, showed homogeneous hazard ratios across the five cohorts (pooled HR per 1-SD 1.28, 1.13–1.44, *I*^2^ = 0%). Its *C*-index was lower than that of the 12 remaining genes, which include TMIGD3 and SCUBE2, in SCAN-B test, TCGA and FUSCC, whereas in METABRIC, the cohort with most events, and in Wang the remaining genes did not discriminate. These contrasts rest on point estimates with overlapping intervals and were not tested formally (Table S7). TNBC-19 added nominally significant information to the 14-gene B-cell signature of Conte et al. [15] only in the three RNA-seq cohorts in which the remaining genes discriminated at least as well as the subset. IGG added no significant information to TNBC-19 in any cohort, but it discriminated better in Wang, with no significant difference. The score therefore correlates mainly with B-cell immune infiltration, but these cohorts cannot establish how much of its prognostic information derives from the immune genes. The protective contribution of interferon regulators (IRF1) [69] and of the tumour-suppressor RUNX3 [70], direction-concordant in METABRIC together with an antigen-presentation and lymphocyte programme (CIITA, RFX5, STAT1, TBX21, BATF and NF-*κ*B subunits), is consistent with an immune-active protective axis in TNBC. However, that concordance is nominal and the programme did not replicate in TCGA, where half of these regulators had the same direction as in SCAN-B, as expected by chance, and none survived multiple-testing correction. The high-risk pole was associated more strongly with proliferation regulators (E2F family, EZH2) than with a mesenchymal programme, in line with the immune-cold, highly proliferative biology of poor-prognosis tumours.

An early prognostic window could have practical implications, but the evidence remains incomplete. In METABRIC the score showed no detectable prognostic information among patients who were event-free at five years (HR 0.94, 0.71–1.26), whereas in Wang the late-window estimate was, if anything, higher than the early estimate (1.69, 0.88–3.24, against 1.27). The Wang interval is wide and includes the METABRIC estimate. The direction of the effect was consistent during the first five years, where the hazard ratio per 1-SD ranged from 1.27 to 1.61 across cohorts (fixed-effect pooled 1.42, an estimate that combines the full panel with 18 of the 19 genes in METABRIC and OS with RFS). Given its modest discrimination and the lack of information on treatment benefit, the signature is best positioned as a candidate prognostic marker that requires adequately powered validation of the full panel before prospective evaluation, not as a tool for adjuvant treatment selection. Its added value over standard clinical variables depends on where it is measured. In the full SCAN-B cohort it added 0.060 to the *C*-index of the clinical model (nomogram optimism-corrected *C*-index 0.779), an in-sample estimate as most of those patients were previously used to derive the signature. In METABRIC, the only external cohort in which it was tested, no added value was detected over a clinical model including age, tumour size, grade and nodal status (Δ*C* = 0.013, *−*0.006 to 0.032, likelihood-ratio *p* = 0.064). Against gene-set proxies of PAM50 and OncotypeDX [7, 8] in SCAN-B test, TCGA and METABRIC, the three benchmark cohorts, TNBC-19 had higher point estimates, but the paired differences were significant only in METABRIC. Its advantage over the PAM50 risk-of-recurrence score in SCAN-B test (Δ*C* = 0.065) was also not significant. Neither gene-set proxy reached significance in these cohorts, as expected for assays developed on ER-positive or mixed-subtype populations. Compared with other recent TNBC-specific signatures, TNBC-19, using its published coefficients, was comparable in SCAN-B test and numerically higher in METABRIC and TCGA in independent comparisons. In both cohorts, all the competitors with a higher apparent *C*-index had been trained on the evaluation cohort itself. When every signature was scored by its first principal component, however, TNBC-19 ranked below IGG and Liu 2022 in METABRIC, with overlapping confidence intervals, so the benchmark provides no evidence that TNBC-19 is superior to these signatures. Against IGG, the closest in content and the only TNBC-specific signature assessed using paired tests, TNBC-19 had a higher *C*-index in four of five cohorts, with nominal significance in TCGA and FUSCC. IGG was scored without four of its genes in SCAN-B, the population in which TNBC-19 was derived, and its authors had already evaluated it in SCAN-B, TCGA and METABRIC. In FUSCC and Wang, the two cohorts in which neither signature had previously been evaluated, the comparison favoured TNBC-19 and IGG, respectively.

The study has several limitations. First, the nested cross-validation estimate (*C* = 0.588) and the hold-out estimate (*C* = 0.595, HR *p* = 0.024, four-group log-rank *p* = 0.23) are both well below the apparent performance in the training set (*C* = 0.726). The derivation was also unstable at the gene level: 66 distinct genes were selected across the ten outer folds with only 6 to 8 of the 19 frozen genes being recovered in each fold. TNBC-19 is therefore best viewed as one realisation of a prognostic axis, rather than as a uniquely defined gene set. Its largest coefficients belong to CD79A, TMIGD3 and GBP2, and the *C*-index of the genes outside the 7-gene subset ranged from 0.501 in Wang to 0.648 in TCGA, a variation that was not tested formally. Second, METABRIC was scored on 18 of the 19 genes, because HNRNPH2 is absent from its expression profile. Its omission has little effect on the score where all genes are measured. On that microarray, however, several signature genes are near the lower end of the intensity range in the TNBC cohort (ZNF229, RAD9B and CDH17 at the 6th to 11th percentile of mean intensity, PLCB3 at the 20th), and the 11 genes outside the 7-gene subset did not discriminate there. The significant association in METABRIC (*p* = 0.004) does not, therefore, remove the need for same-platform validation of the full panel. In addition, stratifying by the spatial archetypes of Wang et al. [32] reduced the METABRIC hazard ratio of the 7-gene subset from 1.25 to 1.17 (0.95–1.42) but left the full-panel hazard ratio of SCAN-B test practically unchanged (1.56 and 1.61), so part of the METABRIC signal is shared with those archetypes. Third, the proportional hazards assumption is violated in METABRIC (*p* = 0.018), and the time-varying reanalysis quantifies this and recasts the reported hazard ratio as an early-window effect. Late attenuation was observed only in METABRIC, with both the 18-gene score and the 7-gene subset, and the time-split analysis was prompted by this violation. METABRIC reports all-cause mortality over a long follow-up period, so the late attenuation may partly reflect deaths from other causes, which we did not examine. Wang, the only other cohort with enough late events, did not show this, but its late estimate rests on only 10 events and does not differ significantly from that of METABRIC. Therefore, the issue of whether or not the effect attenuates after five years remains unresolved. Fourth, in FUSCC the association did not reach statistical significance (HR = 1.28 per SD, *p* = 0.075), an effect below the HR of 1.49 detectable with 80% power given its 49 RFS events. Its hazard ratio is homogeneous with those of the other full-panel cohorts (*Q p* = 0.79, Table S7), so the data provide no evidence of cohort-specific attenuation, although a four-cohort heterogeneity test has little power to detect this. FUSCC differs from the other cohorts in three ways at once: the endpoint is RFS rather than OS, the patients are Chinese whereas the other cohorts come from Europe and North America, and the follow-up period is shorter than in SCAN-B and METABRIC. We did not test the endpoint effect directly, although SCAN-B and METABRIC also record recurrence endpoints that would allow it to be separated from the population effect. Fifth, TCGA-BRCA, although providing complete gene coverage, has only 18 OS events and is consequently underpowered, with 80% power to detect only an HR of 1.94 or greater. The directional hazard ratio in this cohort (HR = 1.70 per SD, *p* = 0.059) should be interpreted in light of its wide confidence interval (0.98–2.95). Wang, with 21 events, has 80% power to detect only an HR of 1.84 or greater. It is a single-centre series in which most patients received adjuvant chemotherapy, its patients were selected to have about five years of follow-up unless an event occurred earlier, and its expression was quantified with Salmon and analysed as log2 CPM rather than as StringTie FPKM. The non-significant results in TCGA, FUSCC and Wang are therefore compatible with limited statistical power and do not establish that the effect is absent, in contrast to METABRIC (146 events, minimum detectable HR of 1.26), which reached significance with an HR per 1-SD of 1.27, barely above that threshold. Sixth, all clinical-integration estimates in SCAN-B (the multivariable model, the nomogram, the reclassification metrics, the chemotherapy interaction and the subtype-specific *C*-indices) are in-sample, because the training set comprised 80% of that cohort. Only the METABRIC analysis provided an external estimate of added value over clinical variables, and no added value was detected. Seventh, all time-to-event analyses, including the inverse-probability-of-censoring-weighted reclassification metrics, assume non-informative censoring. The population-based ascertainment of SCAN-B and the follow-up of most external cohorts make substantial outcome-dependent loss to follow-up unlikely, but the Wang series was selected on follow-up, and informative censoring cannot be formally excluded. Eighth, all the cohorts are retrospective, and the patients were treated before neoadjuvant chemoimmunotherapy became standard for early TNBC [5]. For that reason, the prognostic value of the score in that setting is unknown. Finally, the comparison with histopathological TIL assessment is limited to correlations. In Wang, the score correlated negatively with pathologist-assessed stromal TILs, but 21 events do not allow its added prognostic value over these to be estimated. SCAN-B provides only a pathologist estimate of lymphocyte content on the RNAlater-preserved tumour piece, available for a minority of patients. The standard stromal TILs recorded in FUSCC were not analysed here. A head-to-head comparison of prognostic value is a priority.

Future work should address four complementary priorities. (i) Validation of the full panel in an adequately powered RNA-seq cohort, with standardised stromal TIL assessment in the same tumours, to establish the incremental value of the transcriptomic score beyond clinical variables and a clinically available biomarker. (ii) Evaluation of the score in terms of recurrence and breast-cancer-specific endpoints in SCAN-B and METABRIC, which record these data, to separate the effect of the endpoint from that of the population and to test whether the late attenuation in METABRIC reflects deaths from other causes. (iii) If that validation holds, derivation and external validation of a risk threshold before any prospective evaluation, which would have to include patients treated with current neoadjuvant chemoimmunotherapy and show value over pathological response and residual disease. (iv) Mapping of CD79A and GBP2, the two largest protective coefficients, and of TMIGD3 and SCUBE2, selected in every cross-validation fold and outside the 7-gene subset, in spatially resolved series such as that of Wang et al. [32], to establish which immune and tumour compartments the score reflects.

## Conclusion

TNBC-19 is a 19-gene signature with published coefficients whose score is inversely associated with immune infiltration, as shown by immune gene sets, most strongly for B cells, and, in the Wang series, by pathologist-assessed stromal tumour-infiltrating lymphocytes (TILs). How much of its prognostic information comes from the immune genes is unresolved. The 7-gene subset, weighted towards CD79A and GBP2, showed homogeneous hazard ratios across cohorts. The remaining genes discriminated at least as well as the subset in the hold-out set, TCGA and FUSCC but not in METABRIC or Wang. These comparisons were not formally tested. Gene selection also varied across cross-validation folds. TNBC-19 should therefore be regarded as one realisation of a prognostic axis linked to immune infiltration, rather than as a uniquely defined gene set. Discrimination was modest on RNA-seq and the METABRIC microarray, where 18 of the 19 genes were scored. During the first five years after diagnosis, a time window selected post hoc, the hazard ratio exceeded 1 in the hold-out set as well as in all four external cohorts, with no detectable heterogeneity. The association reached statistical significance in the hold-out set and METABRIC. It attenuated after five years in METABRIC, the cohort with most late events, but not in Wang, where the late estimate was based on just 10 events. The issue of whether or not the association persists beyond five years therefore remains unresolved. The added prognostic value over clinical variables was small and not statistically significant in METABRIC, the only external cohort in which this was assessed. TNBC-19 did not show a consistent advantage over published signatures, and its added value beyond that of a related B-cell signature and stromal TIL assessment remains unestablished. Adequately powered validation of the full panel on RNA-seq, with stromal TILs assessed in the same tumours, should precede prospective evaluation. The score is not yet suitable for clinical application, and its prognostic value in patients treated with neoadjuvant chemoimmunotherapy is unknown.

## Supplementary material

Supplementary material is available online as a separate file. It contains Supplementary Tables S1–S13 and Supplementary Figures S1–S14.

## Author contributions

CFL: conceptualization, methodology, software, data curation, formal analysis, validation, funding acquisition, writing (original draft) and writing (review and editing). LMR: methodology, software, formal analysis, writing (original draft) and writing (review and editing). PVdR: conceptualization, validation, funding acquisition, writing (original draft) and writing (review and editing). All authors read and approved the final manuscript.

## Data Availability

All data analysed in this study are publicly available from the repositories listed in the Data and code availability section of the manuscript. The analysis pipeline, its configuration, the frozen signature and the reference outputs of every script are available at https://github.com/MALL-Lab/TNBC19_paper and archived in Zenodo, https://doi.org/10.5281/zenodo.24585448.

https://doi.org/10.5281/zenodo.24585448

https://doi.org/10.17632/yzxtxn4nmd.3

https://portal.gdc.cancer.gov/projects/TCGA-BRCA

https://www.cbioportal.org/study/summary?id=brca_metabric

https://doi.org/10.6084/m9.figshare.19783498.v5

https://doi.org/10.5281/zenodo.14204217

## Acknowledgements

Project PID2024-162441OA-I00 funded by MICIU/AEI/10.13039/501100011033 and by ERDF, EU. This work was also supported by RePo-SUDOE (project reference S1/1.1/P0033), a project co-financed by the Interreg Sudoe Programme through the European Regional Development Fund (ERDF). Funding for open access charge: Universidade da Coruña/CISUG. This research project was made possible through the access granted by the Galician Supercomputing Center (CESGA) to its supercomputing infrastructure. The results shown here are in whole or part based upon data generated by the TCGA Research Network: https://www.cancer.gov/tcga. We thank a professional editing service for English language editing of the manuscript.

The authors used Claude Opus 4 and 5 models (Anthropic), through Claude Code in Visual Studio Code and in the Claude desktop application, between April and November 2026, to assist with writing, refactoring and running the analysis code, with an internal audit of the numerical consistency of the manuscript, and with drafting and copy-editing parts of the text. The study was conceived, designed and directed by the authors, who made every methodological and editorial decision and interpreted all results, and every number, table and figure reported here is produced by the scripts of the accompanying repository. The authors reviewed and edited all content and take full responsibility for it.

## Ethics statement

This study was a secondary analysis of publicly available, de-identified data, so no further ethics approval was required. The ethics approval and consent procedures of the original studies are described in their publications [25, 27, 28, 30, 32].

## Data and code availability

The datasets analysed during the current study are available from the following repositories. SCAN-B is in the Mendeley Data repository, https://doi.org/10.17632/yzxtxn4nmd.3 [33]. TCGA-BRCA is in the GDC, https://portal.gdc.cancer.gov/projects/TCGA-BRCA [34]. METABRIC is in cBioPortal, https://www.cbioportal.org/study/summary?id=brca_metabric [37], and the expression profile used was brca_metabric_mrna (portal version 7.2.0, retrieved on 25 October 2026). The FUSCC-TNBC expression data are in the figshare repository, https://doi.org/10.6084/m9.figshare.19783498.v5 [38], and the recurrence-free survival data in supplementary Table S1 of Jiang et al. [30]. The spatial transcriptomics TNBC series of Wang et al. [32] is in the Zenodo repository, https://doi.org/10.5281/zenodo.14204217 [39]. Per-patient values derived from the Wang series are not redistributed, because its public release declares no licence. The CollecTRI network used for the transcription factor analysis was downloaded from OmniPath on 5 August 2026 and is versioned with the analysis code. The complete analysis pipeline (R 4.5.2, with the package versions recorded alongside the code), its configuration and the reference outputs of every script are available at https://github.com/MALL-Lab/TNBC19_paper and archived in Zenodo (DOI 10.5281/zenodo.24585448) [71]. The code is under the MIT licence, and the results, figures, frozen signature files and documentation are under CC BY 4.0. The CollecTRI network keeps the licences of its sources.

## References

1. Bray F, Laversanne M, Sung H, Ferlay J, Siegel RL, Soerjomataram I, et al. Global cancer statistics 2022: GLOBOCAN estimates of incidence and mortality worldwide for 36 cancers in 185 countries. CA Cancer J Clin. 2024;74(3):229–63. 10.3322/caac.21834.

2. Foulkes WD, Smith IE, Reis-Filho JS. Triple-negative breast cancer. N Engl J Med. 2010;363(20):1938–48. 10.1056/NEJMra1001389.

3. Dent R, Trudeau M, Pritchard KI, Hanna WM, Kahn HK, Sawka CA, et al. Triple-negative breast cancer: clinical features and patterns of recurrence. Clin Cancer Res. 2007;13(15):4429–34. 10.1158/1078-0432.CCR-06-3045.

4. Bianchini G, De Angelis C, Licata L, Gianni L. Treatment landscape of triple-negative breast cancer – expanded options, evolving needs. Nat Rev Clin Oncol. 2022;19(2):91–113. 10.1038/s41571-021-00565-2.

5. Schmid P, Cortés J, Pusztai L, McArthur H, Kümmel S, Bergh J, et al. Pembrolizumab for early triple-negative breast cancer. N Engl J Med. 2020;382(9):810–21. 10.1056/NEJMoa1910549.

6. Garrido-Castro AC, Lin NU, Polyak K. Insights into molecular classifications of triple-negative breast cancer: improving patient selection for treatment. Cancer Discov. 2019;9(2):176–98. 10.1158/2159-8290.CD-18-1177.

7. Parker JS, Mullins M, Cheang MCU, Leung S, Voduc D, Vickery T, et al. Supervised risk predictor of breast cancer based on intrinsic subtypes. J Clin Oncol. 2009;27(8):1160–7. 10.1200/JCO.2008.18.1370.

8. Paik S, Shak S, Tang G, Kim C, Baker J, Cronin M, et al. A multigene assay to predict recurrence of tamoxifen-treated, node-negative breast cancer. N Engl J Med. 2004;351(27):2817–26. 10.1056/NEJMoa041588.

9. van ’t Veer LJ, Dai H, van de Vijver MJ, He YD, Hart AAM, Mao M, et al. Gene expression profiling predicts clinical outcome of breast cancer. Nature. 2002;415(6871):530–6. 10.1038/415530a.

10. van de Vijver MJ, He YD, van ’t Veer LJ, Dai H, Hart AAM, Voskuil DW, et al. A gene-expression signature as a predictor of survival in breast cancer. N Engl J Med. 2002;347(25):1999–2009. 10.1056/NEJMoa021967.

11. Prat A, Adamo B, Cheang MCU, Anders CK, Carey LA, Perou CM. Molecular characterization of basal-like and non-basal-like triple-negative breast cancer. Oncologist. 2013;18(2):123–33. 10.1634/theoncologist.2012-0397.

12. Wu S, Pan R, Lu J, Wu X, Xie J, Tang H, et al. Development and verification of a prognostic ferroptosis-related gene model in triple-negative breast cancer. Front Oncol. 2022;12:896927. 10.3389/fonc.2022.896927.

13. Sha S, Si L, Wu X, Chen Y, Xiong H, Xu Y, et al. Prognostic analysis of cuproptosis-related gene in triple-negative breast cancer. Front Immunol. 2022;13:922780. 10.3389/fimmu.2022.922780.

14. Zhang B, Zhao R, Wang Q, Zhang Y-J, Yang L, Yuan Z-J, et al. An EMT-related gene signature to predict the prognosis of triple-negative breast cancer. Adv Ther. 2023;40(10):4339–57. 10.1007/s12325-023-02577-z.

15. Conte B, Brasó-Maristany F, Hernández AR, Pascual T, Villacampa G, Schettini F, et al. A 14-gene B-cell immune signature in early-stage triple-negative breast cancer (TNBC): a pooled analysis of seven studies. EBioMedicine. 2024;102:105043. 10.1016/j.ebiom.2024.105043.

16. Chen C, Lin C-J, Li S-Y, Hu X, Shao Z-M. Identification of a novel signature with prognostic value in triple-negative breast cancer through clinico-transcriptomic analysis. Ann Transl Med. 2022;10(20):1095. 10.21037/atm-22-1931.

17. Collins GS, Reitsma JB, Altman DG, Moons KGM. Transparent reporting of a multivariable prediction model for individual prognosis or diagnosis (TRIPOD): the TRIPOD statement. Ann Intern Med. 2015;162(1):55–63. 10.7326/M14-0697.

18. McShane LM, Altman DG, Sauerbrei W, Taube SE, Gion M, Clark GM. Reporting recommendations for tumor marker prognostic studies (REMARK). J Natl Cancer Inst. 2005;97(16):1180–4. 10.1093/jnci/dji237.

19. Sukumar J, Gast K, Quiroga D, Lustberg M, Williams N. Triple-negative breast cancer: promising prognostic biomarkers currently in development. Expert Rev Anticancer Ther. 2021;21(2):135–48. 10.1080/14737140.2021.1840984.

20. Lehmann BD, Bauer JA, Chen X, Sanders ME, Chakravarthy AB, Shyr Y, et al. Identification of human triple-negative breast cancer subtypes and preclinical models for selection of targeted therapies. J Clin Invest. 2011;121(7):2750–67. 10.1172/JCI45014.

21. Burstein MD, Tsimelzon A, Poage GM, Covington KR, Contreras A, Fuqua SAW, et al. Comprehensive genomic analysis identifies novel subtypes and targets of triple-negative breast cancer. Clin Cancer Res. 2015;21(7):1688–98. 10.1158/1078-0432.CCR-14-0432.

22. Loi S, Drubay D, Adams S, Pruneri G, Francis PA, Lacroix-Triki M, et al. Tumor-infiltrating lymphocytes and prognosis: a pooled individual patient analysis of early-stage triple-negative breast cancers. J Clin Oncol. 2019;37(7):559–69. 10.1200/JCO.18.01010.

23. Denkert C, von Minckwitz G, Darb-Esfahani S, Lederer B, Heppner BI, Weber KE, et al. Tumour-infiltrating lymphocytes and prognosis in different subtypes of breast cancer: a pooled analysis of 3771 patients treated with neoadjuvant therapy. Lancet Oncol. 2018;19(1):40–50. 10.1016/S1470-2045(17)30904-X.

24. Gruosso T, Gigoux M, Manem VSK, Bertos N, Zuo D, Perlitch I, et al. Spatially distinct tumor immune microenvironments stratify triple-negative breast cancers. J Clin Invest. 2019;129(4):1785–800. 10.1172/JCI96313.

25. Staaf J, Häkkinen J, Hegardt C, Saal LH, Kimbung S, Hedenfalk I, et al. RNA sequencing-based single sample predictors of molecular subtype and risk of recurrence for clinical assessment of early-stage breast cancer. NPJ Breast Cancer. 2022;8:94. 10.1038/s41523-022-00465-3.

26. Brueffer C, Vallon-Christersson J, Grabau D, Ehinger A, Häkkinen J, Hegardt C, et al. Clinical value of RNA sequencing-based classifiers for prediction of the five conventional breast cancer biomarkers: a report from the population-based multicenter Sweden Cancerome Analysis Network-Breast Initiative. JCO Precis Oncol. 2018;2:1–18. 10.1200/PO.17.00135.

27. Cancer Genome Atlas Network. Comprehensive molecular portraits of human breast tumours. Nature. 2012;490(7418):61–70. 10.1038/nature11412.

28. Curtis C, Shah SP, Chin S-F, Turashvili G, Rueda OM, Dunning MJ, et al. The genomic and transcriptomic architecture of 2,000 breast tumours reveals novel subgroups. Nature. 2012;486(7403):346–52. 10.1038/nature10983.

29. Rueda OM, Sammut S-J, Seoane JA, Chin S-F, Caswell-Jin JL, Callari M, et al. Dynamics of breast-cancer relapse reveal late-recurring ER-positive genomic subgroups. Nature. 2019;567(7748):399–404. 10.1038/s41586-019-1007-8.

30. Jiang Y-Z, Ma D, Suo C, Shi J, Xue M, Hu X, et al. Genomic and transcriptomic landscape of triple-negative breast cancers: subtypes and treatment strategies. Cancer Cell. 2019;35(3):428–440.e5. 10.1016/j.ccell.2019.02.001.

31. Chen Q, Liu Y, Gao Y, Zhang R, Hou W, Cao Z, et al. A comprehensive genomic and transcriptomic dataset of triple-negative breast cancers. Sci Data. 2022;9(1):587. 10.1038/s41597-022-01681-z.

32. Wang X, Venet D, Lifrange F, Larsimont D, Rediti M, Stenbeck L, et al. Spatial transcriptomics reveals substantial heterogeneity in triple-negative breast cancer with potential clinical implications. Nat Commun. 2024;15:10232. 10.1038/s41467-024-54145-w.

33. Vallon-Christersson J. RNA Sequencing-Based Single Sample Predictors of Molecular Subtype and Risk of Recurrence for Clinical Assessment of Early-Stage Breast Cancer. Mendeley Data. 2023. 10.17632/yzxtxn4nmd.3.

34. TCGA-BRCA: Breast Invasive Carcinoma. NCI Genomic Data Commons. GDC Data Release 45.0. https://portal.gdc.cancer.gov/projects/TCGA-BRCA. Accessed 23 Mar 2026.

35. Cerami E, Gao J, Dogrusoz U, Gross BE, Sumer SO, Aksoy BA, et al. The cBio cancer genomics portal: an open platform for exploring multidimensional cancer genomics data. Cancer Discov. 2012;2(5):401–4. 10.1158/2159-8290.CD-12-0095.

36. Gao J, Aksoy BA, Dogrusoz U, Dresdner G, Gross B, Sumer SO, et al. Integrative analysis of complex cancer genomics and clinical profiles using the cBioPortal. Sci Signal. 2013;6(269):pl1. 10.1126/scisignal.2004088.

37. Breast Cancer (METABRIC, Nature 2012 & Nat Commun 2016). cBioPortal for Cancer Genomics. https://www.cbioportal.org/study/summary?id=brca_metabric. Accessed 23 Mar 2026.

38. Chen Q, Liu Y, Gao Y, Zhang R, Hou W, Cao Z, et al. A comprehensive genomic and transcriptomic dataset of triple-negative breast cancers. figshare. 2022. 10.6084/m9.figshare.19783498.v5.

39. Venet D. ST TNBC. Zenodo. 2024. 10.5281/zenodo.14204217.

40. Tibshirani R. Regression shrinkage and selection via the lasso. J R Stat Soc Ser B Methodol. 1996;58(1):267–88. 10.1111/j.2517-6161.1996.tb02080.x.

41. Tibshirani R. The lasso method for variable selection in the Cox model. Stat Med. 1997;16(4):385–95. 10.1002/(SICI)1097-0258(19970228)16:4<385:: AID-SIM380>3.0.CO;2-3.

42. Friedman JH, Hastie T, Tibshirani R. Regularization paths for generalized linear models via coordinate descent. J Stat Softw. 2010;33(1):1–22. 10.18637/jss.v033.i01.

43. Simon N, Friedman JH, Hastie T, Tibshirani R. Regularization paths for Cox’s proportional hazards model via coordinate descent. J Stat Softw. 2011;39(5):1–13. 10.18637/jss.v039.i05.

44. Benjamini Y, Hochberg Y. Controlling the false discovery rate: a practical and powerful approach to multiple testing. J R Stat Soc Ser B Methodol. 1995;57(1):289–300. 10.1111/j.2517-6161.1995.tb02031.x.

45. Harrell FE Jr., Califf RM, Pryor DB, Lee KL, Rosati RA. Evaluating the yield of medical tests. JAMA. 1982;247(18):2543–6. 10.1001/jama.1982.03320430047030.

46. Varma S, Simon R. Bias in error estimation when using cross-validation for model selection. BMC Bioinformatics. 2006;7:91. 10.1186/1471-2105-7-91.

47. Heagerty PJ, Lumley T, Pepe MS. Time-dependent ROC curves for censored survival data and a diagnostic marker. Biometrics. 2000;56(2):337–44. 10.1111/j.0006-341X.2000.00337.x.

48. Blanche P, Dartigues J-F, Jacqmin-Gadda H. Estimating and comparing time-dependent areas under receiver operating characteristic curves for censored event times with competing risks. Stat Med. 2013;32(30):5381–97. 10.1002/sim.5958.

49. van Houwelingen HC. Validation, calibration, revision and combination of prognostic survival models. Stat Med. 2000;19(24):3401–15. 10.1002/1097-0258(20001230)19:24<3401::AID-SIM554>3.0.CO;2-2.

50. Graf E, Schmoor C, Sauerbrei W, Schumacher M. Assessment and comparison of prognostic classification schemes for survival data. Stat Med. 1999;18(17-18):2529–45. 10.1002/(SICI)1097-0258(19990915/30)18:17/18<2529::AID-SIM274>3.0.CO;2-5.

51. Mogensen UB, Ishwaran H, Gerds TA. Evaluating random forests for survival analysis using prediction error curves. J Stat Softw. 2012;50(11):1–23. 10.18637/jss.v050.i11.

52. Vickers AJ, Elkin EB. Decision curve analysis: a novel method for evaluating prediction models. Med Decis Making. 2006;26(6):565–74. 10.1177/0272989X06295361.

53. Grambsch PM, Therneau TM. Proportional hazards tests and diagnostics based on weighted residuals. Biometrika. 1994;81(3):515–26. 10.1093/biomet/81.3.515.

54. Therneau TM, Grambsch PM. Modeling survival data: extending the Cox model. New York: Springer; 2000. (Statistics for Biology and Health). 10.1007/978-1-4757-3294-8.

55. Badia-i-Mompel P, Vélez Santiago J, Braunger J, Geiss C, Dimitrov D, Müller-Dott S, et al. decoupleR: ensemble of computational methods to infer biological activities from omics data. Bioinform Adv. 2022;2(1):vbac016. 10.1093/bioadv/vbac016.

56. Müller-Dott S, Tsirvouli E, Vazquez M, Ramirez Flores RO, Badia-i-Mompel P, Fallegger R, et al. Expanding the coverage of regulons from high-confidence prior knowledge for accurate estimation of transcription factor activities. Nucleic Acids Res. 2023;51(20):10934–49. 10.1093/nar/gkad841.

57. Türei D, Valdeolivas A, Gul L, Palacio-Escat N, Klein M, Ivanova O, et al. Integrated intra- and intercellular signaling knowledge for multicellular omics analysis. Mol Syst Biol. 2021;17(3):e9923. 10.15252/msb.20209923.

58. Hänzelmann S, Castelo R, Guinney J. GSVA: gene set variation analysis for microarray and RNA-seq data. BMC Bioinformatics. 2013;14:7. 10.1186/1471-2105-14-7.

59. Barbie DA, Tamayo P, Boehm JS, Kim SY, Moody SE, Dunn IF, et al. Systematic RNA interference reveals that oncogenic KRAS-driven cancers require TBK1. Nature. 2009;462(7269):108–12. 10.1038/nature08460.

60. Bindea G, Mlecnik B, Tosolini M, Kirilovsky A, Waldner M, Obenauf AC, et al. Spatiotemporal dynamics of intratumoral immune cells reveal the immune landscape in human cancer. Immunity. 2013;39(4):782–95. 10.1016/j.immuni.2013.10.003.

61. Alsaleem MA, Ball G, Toss MS, Raafat S, Aleskandarany M, Joseph C, et al. A novel prognostic two-gene signature for triple negative breast cancer. Mod Pathol. 2020;33(11):2208–20. 10.1038/s41379-020-0563-7.

62. Liu J, Ling Y, Su N, Li Y, Tian S, Hou B, et al. A novel immune checkpoint-related gene signature for predicting overall survival and immune status in triple-negative breast cancer. Transl Cancer Res. 2022;11(1):181–92. 10.21037/tcr-21-1455.

63. Pu S, Zhou Y, Xie P, Gao X, Liu Y, Ren Y, et al. Identification of necroptosis-related subtypes and prognosis model in triple negative breast cancer. Front Immunol. 2022;13:964118. 10.3389/fimmu.2022.964118.

64. Zhu B, Wang S, Wang R, Wang X. Identification of molecular subtypes and a six-gene risk model related to cuproptosis for triple negative breast cancer. Front Genet. 2022;13:1022236. 10.3389/fgene.2022.1022236.

65. Gul S, Pang J, Yuan H, Chen Y, Yu Q, Wang H, et al. Stemness signature and targeted therapeutic drugs identification for triple negative breast cancer. Sci Data. 2023;10(1):815. 10.1038/s41597-023-02709-8.

66. Sato K, Miura K, Tamori S, Akimoto K. Identification of a gene expression signature to predict the risk of early recurrence and the degree of immune cell infiltration in triple-negative breast cancer. Cancer Genomics Proteomics. 2024;21(3):316–26. 10.21873/cgp.20450.

67. Song X-Q, Shao Z-M. Identification of immune-related prognostic biomarkers in triple-negative breast cancer. Transl Cancer Res. 2024;13(4):1707–20. 10.21037/tcr-23-1554.

68. Harrell FE Jr. Regression modeling strategies: with applications to linear models, logistic and ordinal regression, and survival analysis. 2nd ed. Cham: Springer; 2015. (Springer Series in Statistics). 10.1007/978-3-319-19425-7.

69. Schwartz JL, Shajahan AN, Clarke R. The role of interferon regulatory factor-1 (IRF1) in overcoming antiestrogen resistance in the treatment of breast cancer. Int J Breast Cancer. 2011;2011:912102. 10.4061/2011/912102.

70. Chen L-F. Tumor suppressor function of RUNX3 in breast cancer. J Cell Biochem. 2012;113(5):1470–7. 10.1002/jcb.24074.

71. Fernandez-Lozano C, Martínez-Rodríguez L, V.-del-Río P. TNBC-19: analysis code of a 19-gene transcriptomic signature in triple-negative breast cancer, version 1.0.0. Zenodo. 2026. 10.5281/zenodo.24585448.

