## Supplementary Material for "A 19-gene transcriptomic signature associated with immune infiltration and overall survival in triple-negative breast cancer"

Correspondence: Carlos Fernandez-Lozano, Department of Computer Science and Information Technologies, Faculty of Computer Science, Universidade da Coruña, Campus de Elviña s/n, 15071 A Coruña, Spain. E-mail: carlos.fernandez@udc.es

Table S1: Cohort composition and signature coverage (full). Dataset version, platform, events per signature gene present (EPV), and the number of TNBC-19 genes present in each cohort's expression data.

| Cohort | Platform | Dataset version | N | Events | EPV/gene | Genes | Coverage (%) |
|---|---|---|---:|---:|---:|---:|---:|
| SCAN-B training | RNA-seq (StringTie FPKM, adjusted gene matrix) | 2022 release, FPKM (9,206 samples, n=874 TNBC post-filter) | 572 | 164 | 8.63 | 19 | 100 |
| SCAN-B test | RNA-seq (StringTie FPKM, adjusted gene matrix) | 2022 release, FPKM (9,206 samples, n=874 TNBC post-filter) | 143 | 32 | 1.68 | 19 | 100 |
| TCGA TNBC IHC | RNA-seq (fpkm_unstrand, GDC) | GDC Data Release 45.0 + curated IHC TNBC subset | 115 | 18 | 0.95 | 19 | 100 |
| METABRIC TNBC IHC | Microarray (Illumina HT-12 v3) | cBioPortal `brca_metabric_mrna` (19,850 genes, portal v7.2.0, retrieved 25 Oct 2026) + sample IHC clinical (TNBC by ER/PR/HER2) | 276 | 146 | 8.11 | 18 | 94.7 |
| FUSCC-TNBC (RFS) | RNA-seq (FPKM, hg38) | figshare DOI `10.6084/m9.figshare.19783498.v5` (n=357 TNBC) | 357 | 49 | 2.58 | 19 | 100 |
| Wang 2024 | RNA-seq (Salmon counts, $\log_2(\mathrm{CPM}+1)$) | Zenodo DOI `10.5281/zenodo.14204217` (n=92 TNBC with OS) | 92 | 21 | 1.11 | 19 | 100 |

Table S2: Exploratory analyses of the Wang cohort, and stratification of SCAN-B test and METABRIC by the spatial archetypes of Wang. (A) The seven exploratory secondary analyses, each a Cox model of the score per 1-SD, with Benjamini–Hochberg adjustment within the family of seven. (B) Kruskal–Wallis tests of the score across the groups provided with the series. The median score was $-0.128$ in fully inflamed (n = 17), 0.001 in margin-restricted (18), 0.019 in stroma-restricted (33) and 0.145 in immune-desert (23) tumours. (C) Cox OS models in SCAN-B test (full panel) and METABRIC (7-gene subset), restricted to the tumours to which Wang et al. [1] assigned a spatial archetype, without and with stratification by archetype. The score also differed across archetypes in SCAN-B test (Kruskal–Wallis $H = 34.6$, $p < 0.001$) and METABRIC ($H = 76.1$, $p < 0.001$). One patient censored at day 0, who contributes nothing to Cox models or to the $C$-index, is included in N = 92. One tumour with undetermined TIME class was excluded from panel B. In SCAN-B test, 8 of the 133 mapped patients took the archetype of another sample from the same patient.

| **A.** Exploratory secondary analyses | | | | | | |
|---|---|---|---|---|---|---|
| Analysis | Endpoint | N | Events | HR/SD [95% CI] | $p$ | $p_{\mathrm{BH}}$ |
| OS censored at 10 years | OS | 92 | 18 | 1.24 [0.79, 1.97] | 0.349 | 0.489 |
| Invasive disease-free survival | iDFS | 92 | 34 | 1.47 [1.07, 2.02] | 0.018 | 0.114 |
| Recurrence-free survival | RFS | 92 | 27 | 1.36 [0.95, 1.96] | 0.097 | 0.227 |
| Distant recurrence-free survival | DRFS | 92 | 22 | 1.33 [0.88, 2.00] | 0.180 | 0.315 |
| 7-gene subset | OS | 92 | 21 | 1.60 [1.04, 2.46] | 0.033 | 0.114 |
| 12-gene complement | OS | 92 | 21 | 1.01 [0.65, 1.59] | 0.956 | 0.956 |
| Spatial pseudobulk expression | OS | 92 | 21 | 1.17 [0.76, 1.79] | 0.478 | 0.558 |
| **B.** Score across groups (Kruskal–Wallis) | | | | | | |
| Grouping | | N | Groups | $H$ (df) | $p$ | |
| TIME class (pathologist) | | 91 | 4 | 14.41 (3) | 0.002 | |
| Molecular subtype | | 92 | 5 | 11.83 (4) | 0.019 | |
| Spatial archetype | | 92 | 9 | 29.38 (8) | $<0.001$ | |
| **C.** Stratification by spatial archetype | | | | | | |
| Cohort (panel) | Model | N | Events | HR/SD [95% CI] | $p$ | |
| SCAN-B test (Full 19) | Unstratified | 133 | 30 | 1.56 [1.09, 2.25] | 0.015 | |
| SCAN-B test (Full 19) | Stratified | 133 | 30 | 1.61 [1.07, 2.43] | 0.023 | |
| METABRIC (Subset 7) | Unstratified | 258 | 136 | 1.25 [1.06, 1.47] | 0.008 | |
| METABRIC (Subset 7) | Stratified | 258 | 136 | 1.17 [0.95, 1.42] | 0.136 | |

Table S3: TNBC-19 signature genes and their Cox coefficients. The coefficients were learned on SCAN-B training by univariate screening at raw $p < 0.05$ (2,344 genes) followed by LASSO-Cox, with $\lambda$ at the path value whose gene count was closest to 20. Beta $> 0$ indicates a risk-increasing direction for expression z-scored with the training mean and SD. The Age covariate (Beta = 0.0449) was jointly included in the final model but is not a gene and is omitted from the gene table.

| Ensembl ID | Symbol | Beta |
| --- | --- | ---: |
| ENSG00000006607 | FARP2 | 0.0152 |
| ENSG00000079112 | CDH17 | 0.0026 |
| ENSG00000102317 | RBM3 | −0.0103 |
| ENSG00000105369 | CD79A | −0.0936 |
| ENSG00000113805 | CNTN3 | −0.0117 |
| ENSG00000121933 | TMIGD3 | 0.0755 |
| ENSG00000126945 | HNRNPH2 | −0.0048 |
| ENSG00000146250 | PRSS35 | 0.0013 |
| ENSG00000149782 | PLCB3 | 0.0050 |
| ENSG00000151164 | RAD9B | −0.0007 |
| ENSG00000151746 | BICD1 | 0.0159 |
| ENSG00000162645 | GBP2 | −0.0646 |
| ENSG00000163376 | KBTBD8 | −0.0062 |
| ENSG00000163909 | HEYL | 0.0014 |
| ENSG00000168234 | TTC39C | −0.0033 |
| ENSG00000174915 | PTDSS2 | 0.0194 |
| ENSG00000175356 | SCUBE2 | −0.0555 |
| ENSG00000185361 | TNFAIP8L1 | 0.0387 |
| ENSG00000278318 | ZNF229 | −0.0122 |

Table S4: Recently published TNBC-specific prognostic signatures in the head-to-head benchmark. The eleven signatures are listed with their Harrell $C$-index in every cohort where the comparison is independent. All eleven are shown in Fig. 1B, which additionally displays the comparisons with signatures trained on the evaluation cohort. Each competitor score was reconstructed from the gene list of the original publication. The Chen 2022 score kept its published coefficients and their direction, the Conte 2024 score used its published algorithm (the mean of the within-cohort z-scores of its available genes, with higher values indicating lower risk), and the other signatures used the first principal component of the z-scored signature matrix, oriented post hoc in each cohort so that higher values carry higher hazard. A dash marks a cohort that the signature was trained on, or in which fewer than two of its genes were measurable, so no independent estimate is available. TNBC-19 is shown in the last row for reference. [a]Scored on 18 of its 19 genes (HNRNPH2 is absent from the METABRIC profile). [b]Scored on 10, 13 and 12 of its 14 genes in SCAN-B test, TCGA and METABRIC. Its authors had evaluated it in these three cohorts, and the paired comparison with TNBC-19 is given in Table S11. With PC1 scoring, TNBC-19 reaches 0.574 in METABRIC (Table S10).

| | | | Harrell's $C$-index | | |
|---|---|---:|---:|---:|---:|
| Biological programme | Reference | No. genes | SCAN-B test | TCGA | METABRIC |
| Two-gene prognostic | Alsaleem et al. [2] | 2 | – | 0.557 | 0.540 |
| Clinico-transcriptomic | Chen et al. [3] | 6 | 0.444 | – | 0.505 |
| Immune checkpoint | Liu et al. [4] | 3 | 0.567 | – | 0.576 |
| Necroptosis | Pu et al. [5] | 7 | 0.522 | – | 0.528 |
| Ferroptosis | Wu et al. [6] | 15 | 0.574 | – | 0.528 |
| Cuproptosis | Zhu et al. [7] | 6 | 0.595 | – | 0.555 |
| Cancer stemness | Gul et al. [8] | 16 | 0.543 | – | – |
| Epithelial–mesenchymal transition | Zhang et al. [9] | 13 | 0.544 | – | 0.529 |
| B-cell immunity | Conte et al. [10] | 14 | 0.558[b] | 0.532[b] | 0.577[b] |
| Immune / early recurrence | Sato et al. [11] | 18 | – | 0.508 | – |
| Immune infiltration | Song and Shao [12] | 12 | 0.603 | 0.468 | 0.513 |
| **Immune-associated (this work)** | **TNBC-19** | **19** | **0.595** | **0.638** | **0.598**[a] |

Table S5: Paired comparison of TNBC-19 with PAM50 and OncotypeDX. Differences in Harrell's $C$-index ($\Delta C$ = TNBC-19 minus comparator) with 95% percentile intervals and two-sided $p$-values from a paired patient bootstrap ($B = 1{,}000$), with $\Delta C$ computed from unrounded $C$-indices. Rows marked “Cox sign” orient the PC1 proxies by the sign of their Cox coefficient, as in Fig. 1B. That orientation leaves both proxies below 0.5 in METABRIC and OncotypeDX below 0.5 in TCGA, so the rows marked “favourable” orient each of these proxies to maximise its own $C$-index. TNBC-19 uses 18 of its 19 genes in METABRIC. The PAM50 risk-of-recurrence score (ROR) is the nearest-centroid value released with SCAN-B, with its tumour-size term set to T0. With $B = 1{,}000$ the interval limits carry Monte Carlo error, largest in TCGA, where the bootstrap standard error is highest.

| Cohort | Comparator | Orientation | $C$ TNBC-19 | $C$ comparator | $\Delta C$ [95% CI] | $p$ |
|---|---|---|---:|---:|---|---:|
| SCAN-B test | PAM50 (PC1) | Cox sign | 0.595 | 0.548 | 0.047 [−0.067, 0.158] | 0.40 |
| SCAN-B test | OncotypeDX (PC1) | Cox sign | 0.595 | 0.548 | 0.047 [−0.047, 0.140] | 0.30 |
| SCAN-B test | PAM50 ROR | published | 0.595 | 0.530 | 0.065 [−0.066, 0.193] | 0.30 |
| TCGA | PAM50 (PC1) | Cox sign | 0.638 | 0.547 | 0.090 [−0.143, 0.329] | 0.44 |
| TCGA | OncotypeDX (PC1) | Cox sign | 0.638 | 0.498 | 0.139 [−0.081, 0.345] | 0.23 |
| TCGA | OncotypeDX (PC1) | favourable | 0.638 | 0.502 | 0.136 [−0.105, 0.366] | 0.28 |
| METABRIC | PAM50 (PC1) | Cox sign | 0.598 | 0.474 | 0.124 [0.045, 0.199] | 0.006 |
| METABRIC | OncotypeDX (PC1) | Cox sign | 0.598 | 0.474 | 0.124 [0.042, 0.196] | 0.004 |
| METABRIC | PAM50 (PC1) | favourable | 0.598 | 0.526 | 0.071 [0.024, 0.122] | 0.008 |
| METABRIC | OncotypeDX (PC1) | favourable | 0.598 | 0.526 | 0.072 [0.022, 0.123] | 0.004 |

Table S6: Sensitivity of the derivation to the $\lambda$ rule and the screen. (A) Refit of the derivation on SCAN-B training (n = 572) with each $\lambda$ rule, scored in SCAN-B test, with percentile bootstrap intervals of the test $C$-index ($B = 1{,}000$). (B) The same refit with three screens, raw $p < 0.05$ (the procedure that produced the panel), BH FDR $< 0.10$ and no screen, each with the rule closest to 20 genes and with $\lambda_{\min}$. Shared is the number of genes shared with the frozen panel. (C) The $\lambda$ rules compared within a 10-fold cross-validation of the training set. $\lambda_{1se}$ retained no gene in any fit and is omitted. In every row the score combines the selected genes with age, so these $C$-indices are not comparable with the gene-only estimates of Table 2. In C, the per-fold and pooled $\lambda_{\min}$ $C$-indices use 9 folds, because in one fold $\lambda_{\min}$ retained no gene, and its mean gene count includes that fold.

| **A.** $\lambda$ rule, refit in SCAN-B training and scored in SCAN-B test | | | | | |
|---|---|---|---|---|---|
| Rule | $\lambda$ | Genes | $C$ train | $C$ test | Test 95% CI |
| Closest to 20 genes | 0.065 | 19 | 0.705 | 0.613 | [0.512, 0.707] |
| $\lambda_{\min}$ | 0.042 | 66 | 0.806 | 0.660 | [0.562, 0.765] |
| **B.** Screen | | | | | |
| Screen | Rule | Genes | Shared | $C$ train | $C$ test |
| Raw $p < 0.05$ | Closest to 20 | 19 | 19 | 0.705 | 0.613 |
| Raw $p < 0.05$ | $\lambda_{\min}$ | 66 | 16 | 0.806 | 0.660 |
| BH FDR $< 0.10$ | Closest to 20 | 21 | 12 | 0.716 | 0.616 |
| BH FDR $< 0.10$ | $\lambda_{\min}$ | 71 | 10 | 0.814 | 0.651 |
| None | Closest to 20 | 20 | 19 | 0.705 | 0.613 |
| None | $\lambda_{\min}$ | 20 | 19 | 0.705 | 0.613 |
| **C.** 10-fold cross-validation of SCAN-B training | | | | | |
| Rule | | Genes (mean) | | Per-fold $C$, mean (SD) | Pooled $C$ [95% CI] |
| Closest to 20 genes | | 20.2 | | 0.684 (0.073) | 0.676 [0.630, 0.722] |
| $\lambda_{\min}$ | | 51.7 | | 0.656 (0.054) | 0.648 [0.599, 0.697] |

Table S7: Full panel, 7-gene subset and 12-gene complement across the validation cohorts. The frozen TNBC-19 coefficients were applied to each gene set. Full 19 uses all signature genes present (18 in METABRIC, where HNRNPH2 is absent), Subset 7 the 7-gene subset (CDH17, RBM3, CD79A, PRSS35, GBP2, HEYL and TNFAIP8L1) and Complement 12 the remaining genes (11 in METABRIC). In METABRIC the Subset 7 and Full 19 scores correlate at $r = 0.84$. All rows use within-cohort z-scores, so the SCAN-B test full-panel hazard ratio differs slightly from Table 2, which uses the training scaling for the hazard ratio. Pooled estimates are fixed-effect inverse-variance meta-analyses of the log hazard ratio per 1-SD. Those that include FUSCC combine OS and RFS endpoints. The Wang Subset 7 and Complement 12 rows are exploratory secondary analyses, with Benjamini–Hochberg adjusted $p$ of 0.11 and 0.96 within the family of seven analyses in Table S2A. [a]SCAN-B test, TCGA and Wang. [b]SCAN-B test, TCGA and FUSCC, the reference value of the consistency criterion applied to Wang. [c]METABRIC carries 56% of the inverse-variance weight.

| Cohort | Panel | Genes | N | Events | $C$-index [95% CI] | HR/SD [95% CI] | $p$ |
|---|---|---:|---:|---:|---|---|---:|
| SCAN-B test | Full 19 | 19 | 143 | 32 | 0.595 [0.492, 0.698] | 1.52 [1.06, 2.16] | 0.022 |
| SCAN-B test | Subset 7 | 7 | 143 | 32 | 0.536 [0.440, 0.633] | 1.18 [0.84, 1.65] | 0.341 |
| SCAN-B test | Complement 12 | 12 | 143 | 32 | 0.620 [0.519, 0.721] | 1.60 [1.08, 2.36] | 0.019 |
| TCGA | Full 19 | 19 | 115 | 18 | 0.638 [0.496, 0.780] | 1.70 [0.98, 2.95] | 0.059 |
| TCGA | Subset 7 | 7 | 115 | 18 | 0.588 [0.459, 0.716] | 1.32 [0.82, 2.13] | 0.259 |
| TCGA | Complement 12 | 12 | 115 | 18 | 0.648 [0.523, 0.772] | 1.40 [0.88, 2.23] | 0.153 |
| FUSCC (RFS) | Full 19 | 19 | 357 | 49 | 0.573 [0.491, 0.656] | 1.28 [0.97, 1.69] | 0.075 |
| FUSCC (RFS) | Subset 7 | 7 | 357 | 49 | 0.538 [0.455, 0.622] | 1.22 [0.92, 1.63] | 0.171 |
| FUSCC (RFS) | Complement 12 | 12 | 357 | 49 | 0.572 [0.487, 0.656] | 1.19 [0.91, 1.56] | 0.203 |
| METABRIC | Full 19 | 18 | 276 | 146 | 0.598 [0.552, 0.644] | 1.27 [1.08, 1.49] | 0.004 |
| METABRIC | Subset 7 | 7 | 276 | 146 | 0.596 [0.550, 0.642] | 1.28 [1.09, 1.50] | 0.003 |
| METABRIC | Complement 12 | 11 | 276 | 146 | 0.530 [0.483, 0.576] | 1.06 [0.90, 1.25] | 0.478 |
| Wang | Full 19 | 19 | 92 | 21 | 0.593 [0.463, 0.723] | 1.43 [0.94, 2.19] | 0.096 |
| Wang | Subset 7 | 7 | 92 | 21 | 0.637 [0.508, 0.766] | 1.60 [1.04, 2.46] | 0.033 |
| Wang | Complement 12 | 12 | 92 | 21 | 0.501 [0.369, 0.633] | 1.01 [0.65, 1.59] | 0.956 |
| Pooled Full 19, four RNA-seq cohorts ($I^2 = 0\%$, $Q$ $p = 0.79$) | | | | | | 1.41 [1.18, 1.70] | $<0.001$ |
| Pooled Full 19, three OS cohorts[a] ($I^2 = 0\%$, $Q$ $p = 0.89$) | | | | | | 1.52 [1.19, 1.94] | $<0.001$ |
| Pooled Full 19, without Wang[b] ($I^2 = 0\%$, $Q$ $p = 0.59$) | | | | | | 1.41 [1.15, 1.72] | $<0.001$ |
| Pooled Full 19, five cohorts with METABRIC on 18 genes[c] ($I^2 = 0\%$, $Q$ $p = 0.77$) | | | | | | 1.33 [1.18, 1.50] | $<0.001$ |
| Pooled Subset 7, five cohorts ($I^2 = 0\%$, $Q$ $p = 0.85$) | | | | | | 1.28 [1.13, 1.44] | $<0.001$ |
| Pooled Subset 7, four RNA-seq cohorts ($I^2 = 0\%$, $Q$ $p = 0.71$) | | | | | | 1.28 [1.07, 1.54] | 0.007 |

Table S8: TNBC-19 in METABRIC scored on the 7-gene subset and on the 18 signature genes present in the expression profile, the primary METABRIC analysis. Same cohort (TNBC by IHC), frozen coefficients and within-cohort z-scores. The period-split hazard ratios use the 0–5 year and $\geq 5$ year intervals. The clinical model adjusts for age (natural spline), a T category derived from tumour size, grade 3 versus 1–2 and nodal status in the complete cases. HR denotes the hazard ratio per 1-SD of the score and LRT the likelihood-ratio test of adding the score to the clinical model.

| Quantity | 7 genes | 18 genes |
| --- | --- | --- |
| N, deaths | 276, 146 | 276, 146 |
| Harrell $C$ [95% CI] | 0.596 [0.550, 0.642] | 0.598 [0.552, 0.644] |
| HR [95% CI], $p$ | 1.28 [1.09, 1.50], 0.003 | 1.27 [1.08, 1.49], 0.004 |
| HR 0–5 years [95% CI], $p$ (92 deaths) | 1.50 [1.23, 1.84], $<$0.001 | 1.47 [1.20, 1.79], $<$0.001 |
| HR $\geq 5$ years [95% CI], $p$ (175 patients, 54 deaths) | 0.95 [0.72, 1.25], 0.70 | 0.94 [0.71, 1.26], 0.69 |
| Schoenfeld global $\chi^2$, $p$ | 5.38, 0.020 | 5.64, 0.018 |
| Four-group log-rank $\chi^2$ (3 df), $p$ | 15.49, 0.001 | 21.09, $<$0.001 |
| Log-rank $p$, split at the median | $<$0.001 | $<$0.001 |
| Clinical model (262 patients, 139 deaths) | | |
| $C$, clinical variables | 0.626 | 0.626 |
| $C$, clinical variables and score | 0.649 | 0.639 |
| Adjusted HR [95% CI], $p$ | 1.20 [1.01, 1.43], 0.037 | 1.19 [0.99, 1.42], 0.063 |
| LRT $\chi^2$ (1 df), $p$ | 4.40, 0.036 | 3.44, 0.064 |

Table S9: Cohort-wide proportional-hazards sensitivity analysis. Standard Cox, time-varying (risk score interacted with $\log t$), period-split (0–5 y vs $\geq 5$ y), and 5-year landmark models are compared per cohort. The global proportional hazards (PH) test of the standard model is reported per cohort. In Wang, one patient censored at day 0 is excluded from these models (N = 91), which leaves the standard Cox estimate identical to that of Table 2 (N = 92).

| Cohort | Endpoint | Model | HR | CI low | CI high | p | N | Events | PH $\chi^2$ | PH p |
|---|---|---|---|---|---|---|---|---|---|---|
| SCAN-B test | OS | Standard Cox | 1.51 | 1.06 | 2.15 | 0.024 | 143 | 32 | 0.024 | 0.876 |
| SCAN-B test | OS | Time-varying, baseline | 8.15 | 0.09 | 717.54 | 0.359 | 143 | 32 | 0.024 | 0.876 |
| SCAN-B test | OS | Time-varying, $\times \log t$ | 0.79 | 0.42 | 1.48 | 0.459 | 143 | 32 | 0.024 | 0.876 |
| SCAN-B test | OS | Period 0–5 y | 1.61 | 1.07 | 2.43 | 0.023 | 143 | 23 | 0.024 | 0.876 |
| SCAN-B test | OS | Period $\geq 5$ y | 1.24 | 0.61 | 2.49 | 0.551 | 97 | 9 | 0.024 | 0.876 |
| SCAN-B test | OS | Landmark 5 y | 1.24 | 0.61 | 2.49 | 0.551 | 97 | 9 | 0.024 | 0.876 |
| TCGA | OS | Standard Cox | 1.70 | 0.98 | 2.95 | 0.059 | 115 | 18 | 0.000 | 0.991 |
| TCGA | OS | Time-varying, baseline | 5.05 | 0.04 | 605.64 | 0.508 | 115 | 18 | 0.000 | 0.991 |
| TCGA | OS | Time-varying, $\times \log t$ | 0.85 | 0.43 | 1.71 | 0.652 | 115 | 18 | 0.000 | 0.991 |
| TCGA | OS | Period 0–5 y | 1.51 | 0.85 | 2.70 | 0.159 | 115 | 15 | 0.000 | 0.991 |
| TCGA | OS | Period $\geq 5$ y | 5.18 | 0.44 | 60.87 | 0.191 | 25 | 3 | 0.000 | 0.991 |
| TCGA | OS | Landmark 5 y | – | – | – | – | 25 | 3 | 0.000 | 0.991 |
| METABRIC | OS | Standard Cox | 1.27 | 1.08 | 1.49 | 0.004 | 276 | 146 | 5.643 | 0.018 |
| METABRIC | OS | Time-varying, baseline | 6.27 | 1.71 | 22.93 | 0.006 | 276 | 146 | 5.643 | 0.018 |
| METABRIC | OS | Time-varying, $\times \log t$ | 0.80 | 0.67 | 0.96 | 0.015 | 276 | 146 | 5.643 | 0.018 |
| METABRIC | OS | Period 0–5 y | 1.47 | 1.20 | 1.79 | $<0.001$ | 276 | 92 | 5.643 | 0.018 |
| METABRIC | OS | Period $\geq 5$ y | 0.94 | 0.71 | 1.26 | 0.693 | 175 | 54 | 5.643 | 0.018 |
| METABRIC | OS | Landmark 5 y | 0.94 | 0.71 | 1.26 | 0.693 | 175 | 54 | 5.643 | 0.018 |
| FUSCC | RFS | Standard Cox | 1.28 | 0.97 | 1.69 | 0.075 | 357 | 49 | 0.013 | 0.908 |
| FUSCC | RFS | Time-varying, baseline | 1.38 | 0.13 | 14.94 | 0.792 | 357 | 49 | 0.013 | 0.908 |
| FUSCC | RFS | Time-varying, $\times \log t$ | 0.99 | 0.68 | 1.44 | 0.953 | 357 | 49 | 0.013 | 0.908 |
| FUSCC | RFS | Period 0–5 y | 1.27 | 0.96 | 1.68 | 0.088 | 357 | 48 | 0.013 | 0.908 |
| FUSCC | RFS | Period $\geq 5$ y | 2.04 | 0.21 | 19.99 | 0.541 | 75 | 1 | 0.013 | 0.908 |
| FUSCC | RFS | Landmark 5 y | – | – | – | – | 75 | 1 | 0.013 | 0.908 |
| Wang | OS | Standard Cox | 1.43 | 0.94 | 2.19 | 0.096 | 91 | 21 | 0.866 | 0.352 |
| Wang | OS | Time-varying, baseline | 0.21 | $<0.01$ | 16.64 | 0.488 | 91 | 21 | 0.866 | 0.352 |
| Wang | OS | Time-varying, $\times \log t$ | 1.30 | 0.71 | 2.37 | 0.389 | 91 | 21 | 0.866 | 0.352 |
| Wang | OS | Period 0–5 y | 1.27 | 0.72 | 2.24 | 0.418 | 91 | 11 | 0.866 | 0.352 |
| Wang | OS | Period $\geq 5$ y | 1.69 | 0.88 | 3.24 | 0.116 | 72 | 10 | 0.866 | 0.352 |
| Wang | OS | Landmark 5 y | 1.69 | 0.88 | 3.24 | 0.116 | 72 | 10 | 0.866 | 0.352 |

Table S10: Head-to-head signature benchmark, independent comparisons. TNBC-19 is shown alongside PAM50 and OncotypeDX across SCAN-B test, TCGA, and METABRIC cohorts under the three scoring methods evaluated (Coefs where available, MeanZ of z-scored expression, PC1 of z-scored expression). The eleven recently published TNBC-specific competitors are reported separately in Table S4. Trained on lists the original derivation cohort for each signature. Scaling gives the reference of the per-gene z-scores: the mean and SD of the evaluation cohort itself (external) or the frozen mean and SD of SCAN-B training (train, defined only for TNBC-19). MeanZ and PC1 scores are oriented post hoc in each cohort so that higher values carry higher hazard, whereas Coefs scores keep the direction of the published coefficients. The p column gives the log-rank $p$-value for a median split of each score. With PC1 scoring for every signature, TNBC-19 reached 0.574 [0.528, 0.621] in METABRIC ($p = 0.060$), below the B-cell signature of Conte et al. [10] (0.582) and the three-gene immune-checkpoint signature of Liu et al. [4] (0.576), whereas with its published coefficients it reached 0.598.

| Cohort | Signature | Trained on | Method | Scaling | N avail. | N total | $C$-index | 95% CI | p |
|---|---|---|---|---|---:|---:|---:|---:|---:|
| METABRIC | TNBC-19 | SCAN-B training | Coefs | external | 18 | 19 | 0.598 | [0.552, 0.644] | $<0.001$ |
| METABRIC | TNBC-19 | SCAN-B training | Coefs | train | 18 | 19 | 0.593 | [0.547, 0.640] | $<0.001$ |
| METABRIC | TNBC-19 | SCAN-B training | MeanZ | external | 18 | 19 | 0.547 | [0.498, 0.596] | 0.232 |
| METABRIC | TNBC-19 | SCAN-B training | PC1 | external | 18 | 19 | 0.574 | [0.528, 0.621] | 0.060 |
| METABRIC | OncotypeDX | Multi-cohort | MeanZ | external | 21 | 21 | 0.489 | [0.439, 0.538] | 0.792 |
| METABRIC | OncotypeDX | Multi-cohort | PC1 | external | 21 | 21 | 0.474 | [0.425, 0.523] | 0.564 |
| METABRIC | PAM50 | Multi-cohort | MeanZ | external | 50 | 50 | 0.467 | [0.416, 0.518] | 0.902 |
| METABRIC | PAM50 | Multi-cohort | PC1 | external | 50 | 50 | 0.474 | [0.425, 0.522] | 0.093 |
| SCAN-B test | TNBC-19 | SCAN-B training | Coefs | external | 19 | 19 | 0.595 | [0.492, 0.698] | 0.254 |
| SCAN-B test | TNBC-19 | SCAN-B training | Coefs | train | 19 | 19 | 0.595 | [0.492, 0.697] | 0.423 |
| SCAN-B test | TNBC-19 | SCAN-B training | MeanZ | external | 19 | 19 | 0.586 | [0.478, 0.694] | 0.117 |
| SCAN-B test | TNBC-19 | SCAN-B training | PC1 | external | 19 | 19 | 0.526 | [0.430, 0.623] | 0.053 |
| SCAN-B test | OncotypeDX | Multi-cohort | MeanZ | external | 21 | 21 | 0.536 | [0.431, 0.641] | 0.728 |
| SCAN-B test | OncotypeDX | Multi-cohort | PC1 | external | 21 | 21 | 0.548 | [0.456, 0.640] | 0.748 |
| SCAN-B test | PAM50 | Multi-cohort | MeanZ | external | 50 | 50 | 0.519 | [0.422, 0.616] | 0.177 |
| SCAN-B test | PAM50 | Multi-cohort | PC1 | external | 50 | 50 | 0.548 | [0.449, 0.647] | 0.865 |
| TCGA | TNBC-19 | SCAN-B training | Coefs | external | 19 | 19 | 0.638 | [0.496, 0.780] | 0.133 |
| TCGA | TNBC-19 | SCAN-B training | Coefs | train | 19 | 19 | 0.631 | [0.496, 0.766] | 0.544 |
| TCGA | TNBC-19 | SCAN-B training | MeanZ | external | 19 | 19 | 0.522 | [0.364, 0.679] | 0.412 |
| TCGA | TNBC-19 | SCAN-B training | PC1 | external | 19 | 19 | 0.642 | [0.490, 0.794] | 0.331 |
| TCGA | OncotypeDX | Multi-cohort | MeanZ | external | 21 | 21 | 0.503 | [0.317, 0.689] | 0.336 |
| TCGA | OncotypeDX | Multi-cohort | PC1 | external | 21 | 21 | 0.498 | [0.334, 0.663] | 0.657 |
| TCGA | PAM50 | Multi-cohort | MeanZ | external | 50 | 50 | 0.545 | [0.388, 0.703] | 0.571 |
| TCGA | PAM50 | Multi-cohort | PC1 | external | 50 | 50 | 0.547 | [0.376, 0.719] | 0.875 |

Table S11: TNBC-19 versus the 14-gene B-cell signature (IGG) in the five validation cohorts. IGG is the signature of Conte et al. [10], scored with its published algorithm (the mean of the within-cohort z-scores of its available genes) and TNBC-19 with its frozen coefficients on within-cohort z-scores, on 18 of its 19 genes in METABRIC. Genes is the number of the 14 IGG genes measured in each cohort. $\Delta C$ is TNBC-19 minus IGG, with 95% percentile intervals and two-sided $p$-values from a paired patient bootstrap ($B = 1{,}000$). $\rho$ is the Spearman correlation between the two scores, negative because higher IGG values indicate lower risk. HR/SD is the hazard ratio per 1-SD of IGG in the risk direction. The last two columns give the likelihood-ratio $p$-value for adding each score to a Cox model that contains the other. The endpoint is RFS in FUSCC and OS elsewhere. The comparison is post hoc in every cohort and all $p$-values are nominal. With $B = 1{,}000$, bootstrap $p$-values near 0.05 carry a Monte Carlo error of about 0.01. [a]Cohorts in which the authors of IGG had evaluated it.

| | | | $C$-index | | | | | | LRT $p$, added | |
|---|---|---|---|---|---|---|---|---|---|---|
| Cohort | Events | Genes | TNBC-19 | IGG | IGG HR/SD [95% CI] | $\Delta C$ [95% CI] | $p$ | $\rho$ | TNBC-19 | IGG |
| SCAN-B test[a] | 32 | 10 | 0.595 | 0.558 | 1.20 [0.85, 1.71] | 0.037 [−0.040, 0.118] | 0.35 | −0.57 | 0.036 | 0.63 |
| TCGA[a] | 18 | 13 | 0.638 | 0.532 | 1.04 [0.64, 1.68] | 0.106 [0.012, 0.205] | 0.018 | −0.62 | 0.024 | 0.27 |
| METABRIC[a] | 146 | 12 | 0.598 | 0.577 | 1.26 [1.06, 1.50] | 0.021 [−0.011, 0.053] | 0.20 | −0.73 | 0.18 | 0.33 |
| FUSCC (RFS) | 49 | 13 | 0.573 | 0.508 | 1.04 [0.79, 1.39] | 0.065 [0.005, 0.133] | 0.040 | −0.69 | 0.036 | 0.24 |
| Wang | 21 | 13 | 0.593 | 0.647 | 1.60 [1.06, 2.41] | −0.055 [−0.173, 0.057] | 0.32 | −0.65 | 0.67 | 0.13 |

Table S12: Discrimination of the TNBC-19 risk score within TNBC subtypes in SCAN-B. The full SCAN-B cohort (n = 715) is classified into the Lehmann six-subtype and Burstein four-subtype labels by the signed z-score marker classifier (Methods). The hazard ratio per 1-SD of the score, with the SD computed within each subtype, and its Wald p-value are shown per subtype. The estimates are in-sample, because 572 of the 715 patients belong to the training set.

| Classifier | Subtype | N | Events | $C$-index | 95% CI | HR/SD | p |
|---|---|---:|---:|---:|---|---:|---|
| Lehmann | BL1 | 177 | 54 | 0.725 | [0.660, 0.790] | 2.39 | <0.001 |
| Lehmann | BL2 | 43 | 15 | 0.706 | [0.575, 0.838] | 2.23 | 0.002 |
| Lehmann | IM | 149 | 27 | 0.689 | [0.585, 0.793] | 2.14 | <0.001 |
| Lehmann | LAR | 76 | 23 | 0.671 | [0.546, 0.795] | 1.88 | 0.002 |
| Lehmann | M | 134 | 36 | 0.788 | [0.715, 0.860] | 3.07 | <0.001 |
| Lehmann | MSL | 136 | 41 | 0.634 | [0.540, 0.727] | 1.52 | 0.002 |
| Burstein | BLIA | 197 | 36 | 0.677 | [0.583, 0.771] | 2.05 | <0.001 |
| Burstein | BLIS | 226 | 76 | 0.709 | [0.652, 0.765] | 2.13 | <0.001 |
| Burstein | LAR | 129 | 42 | 0.705 | [0.619, 0.791] | 2.16 | <0.001 |
| Burstein | MES | 163 | 42 | 0.696 | [0.606, 0.786] | 2.28 | <0.001 |

Table S13: Global Benjamini–Hochberg multiple-testing summary across five test families, the univariate tests that contribute to reportable claims. Counts at raw $p < 0.05$, per-family BH 5%, global BH 5%, global BH 10%, and global Bonferroni 5% are reported.

| | | | BH | | | Bonferroni |
|---|---:|---:|---:|---:|---:|---:|
| Test family | Tests | Raw $p < 0.05$ | 5%, family | 5%, global | 10%, global | 5%, global |
| Gene Cox screen, SCAN-B | 15,472 | 2,344 | 495 | 488 | 804 | 16 |
| TF Cox, SCAN-B | 719 | 151 | 56 | 39 | 69 | 0 |
| TF Cox, TCGA | 774 | 46 | 0 | 0 | 0 | 0 |
| TF Cox, METABRIC | 771 | 145 | 1 | 8 | 26 | 0 |
| Immune gene-set Cox, SCAN-B | 10 | 8 | 8 | 7 | 8 | 1 |
| Total | 17,746 | 2,694 | – | 542 | 907 | 17 |

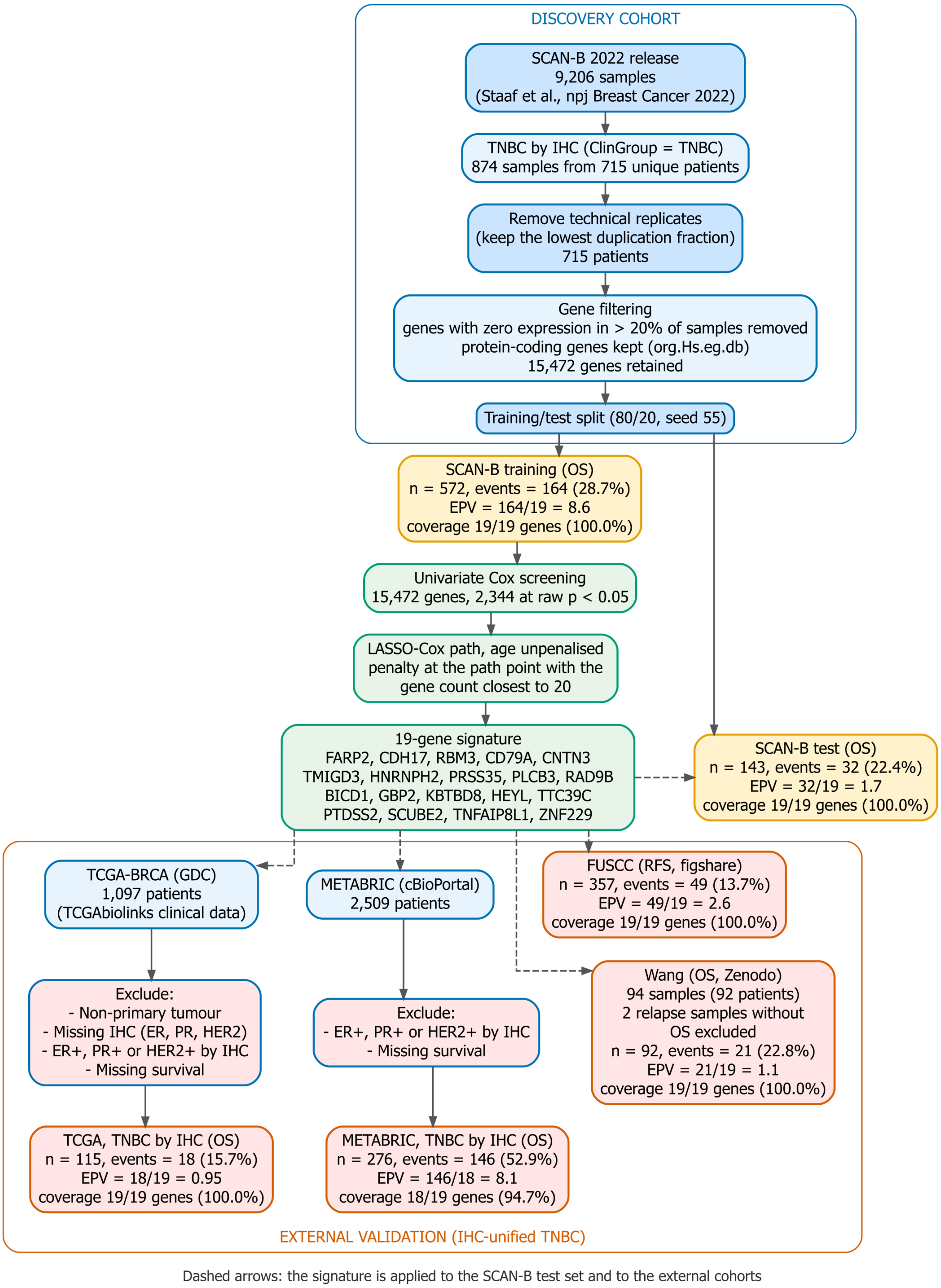


Figure S1: Patient flow through discovery and validation cohorts (study flow diagram). The 19-gene LASSO-Cox signature was derived from 572 training patients, after a univariate Cox screen that retained 2,344 of 15,472 genes at raw $p < 0.05$ and with $\lambda$ set at the point of the path whose gene count was closest to 20. It was evaluated in a 143-patient SCAN-B hold-out and in four external cohorts: TCGA-BRCA TNBC (n = 115), METABRIC TNBC IHC (n = 276, 18 of 19 genes measured on the microarray), FUSCC-TNBC (n = 357, RFS endpoint) and the Wang 2024 spatial transcriptomics series (94 samples from 92 patients, OS endpoint, 2 relapse samples without OS excluded). The genes in the central box are those of Table S3.

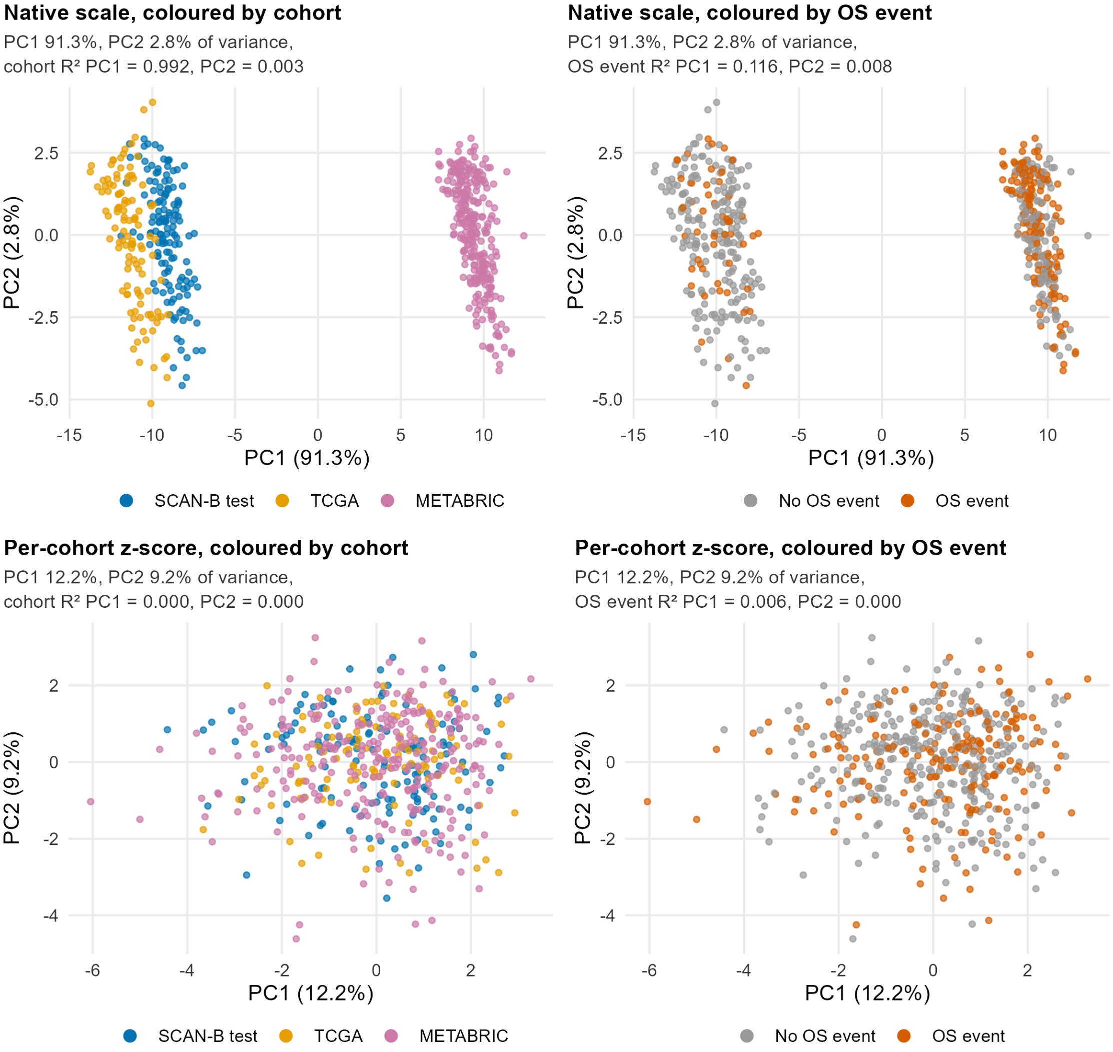


Figure S2: Effect of per-cohort z-scoring. Principal component analysis of SCAN-B test, TCGA and METABRIC on the 18 signature genes measured in all three, coloured by cohort (left column) and by OS event status (right column). Top row: each cohort on its native scale (log2 FPKM for RNA-seq, released microarray values for METABRIC), where cohort identity dominates PC1 ($R^2_{\text{cohort}} = 0.992$). Bottom row: after per-cohort z-scoring, the cohort contribution to PC1 and PC2 drops to zero by construction, and the weak association of raw PC1 with event status ($R^2 = 0.12$), consistent with differences in event rates between cohorts, falls to $R^2 = 0.006$.

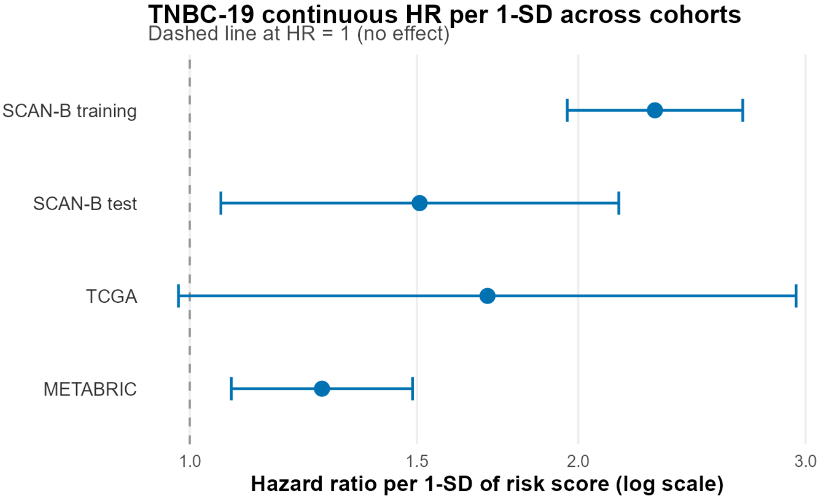


Figure S3: Hazard ratio per 1-SD of the TNBC-19 risk score across cohorts. Error bars are 95% CIs. Dashed line at HR = 1 denotes no effect. This figure complements Table 2. The continuous effect is significant in SCAN-B training (in-sample), SCAN-B test and METABRIC (18 of 19 genes), and directionally consistent but not significant in TCGA (18 events). FUSCC (RFS) and Wang are reported in Table 2.

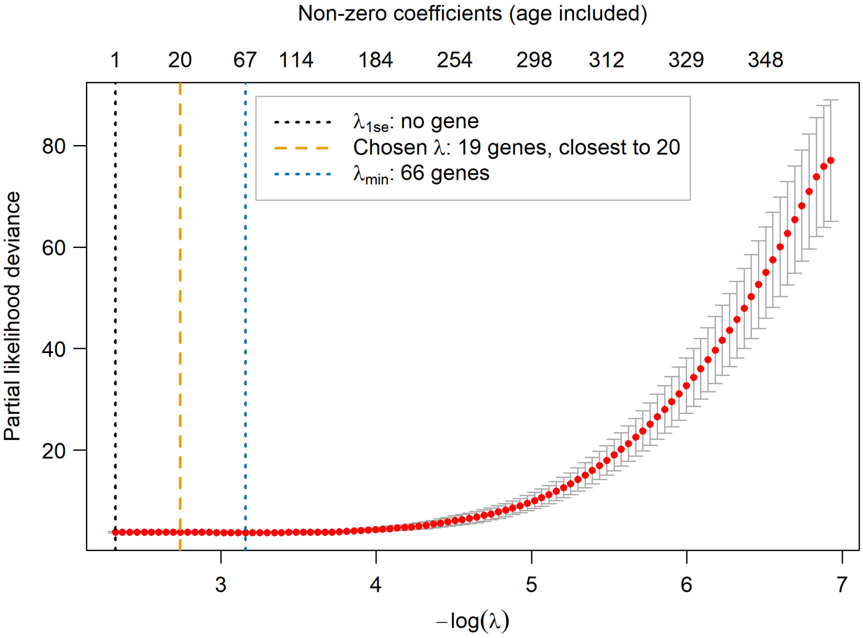


Figure S4: Ten-fold cross-validation curve of the LASSO-Cox fit in SCAN-B training (572 patients, 2,344 screened genes, age unpenalised). Red points are the mean partial-likelihood deviance with $\pm 1$ SE bars, and the top axis gives the number of non-zero coefficients, age included. The dotted lines mark $\lambda_{1se}$ (left, 0.098, no gene retained) and $\lambda_{min}$ (right, 0.042, 66 genes). The dashed orange line marks the $\lambda$ value used for TNBC-19 (0.0646), the point of the path whose gene count was closest to 20, which retained the 19 genes of the panel. The curve is nearly flat across this range, so cross-validation does not single out a model size.

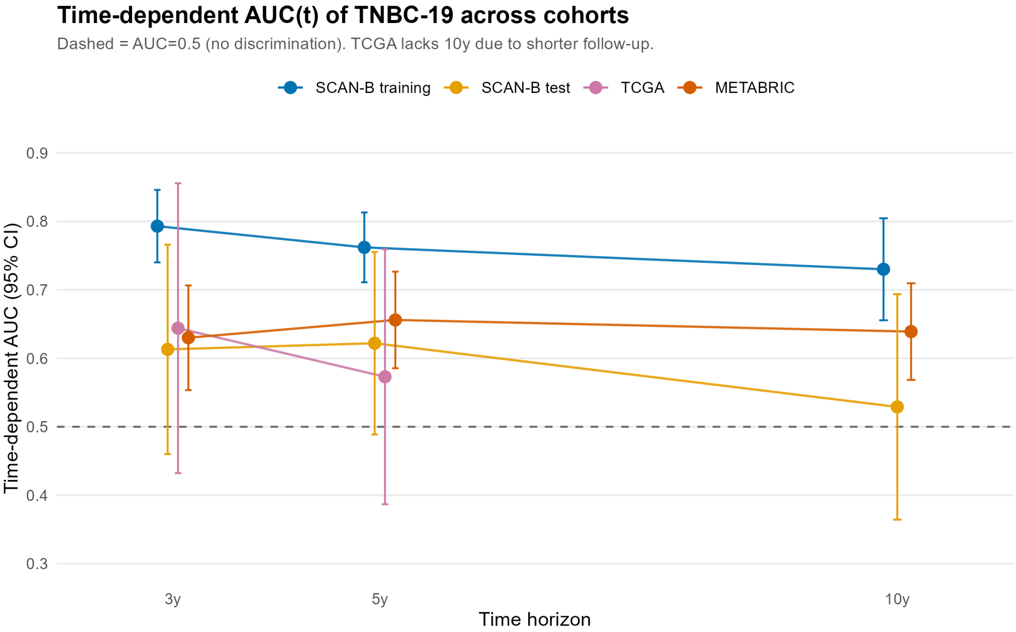


Figure S5: Time-dependent AUC of the risk score at 3, 5 and 10 years per cohort. Error bars are 95% CIs. The decline from 3 to 10 years is visible in SCAN-B training (in-sample) and SCAN-B test, and from 3 to 5 years in TCGA, where no 10-year estimate is available. METABRIC is stable over time.

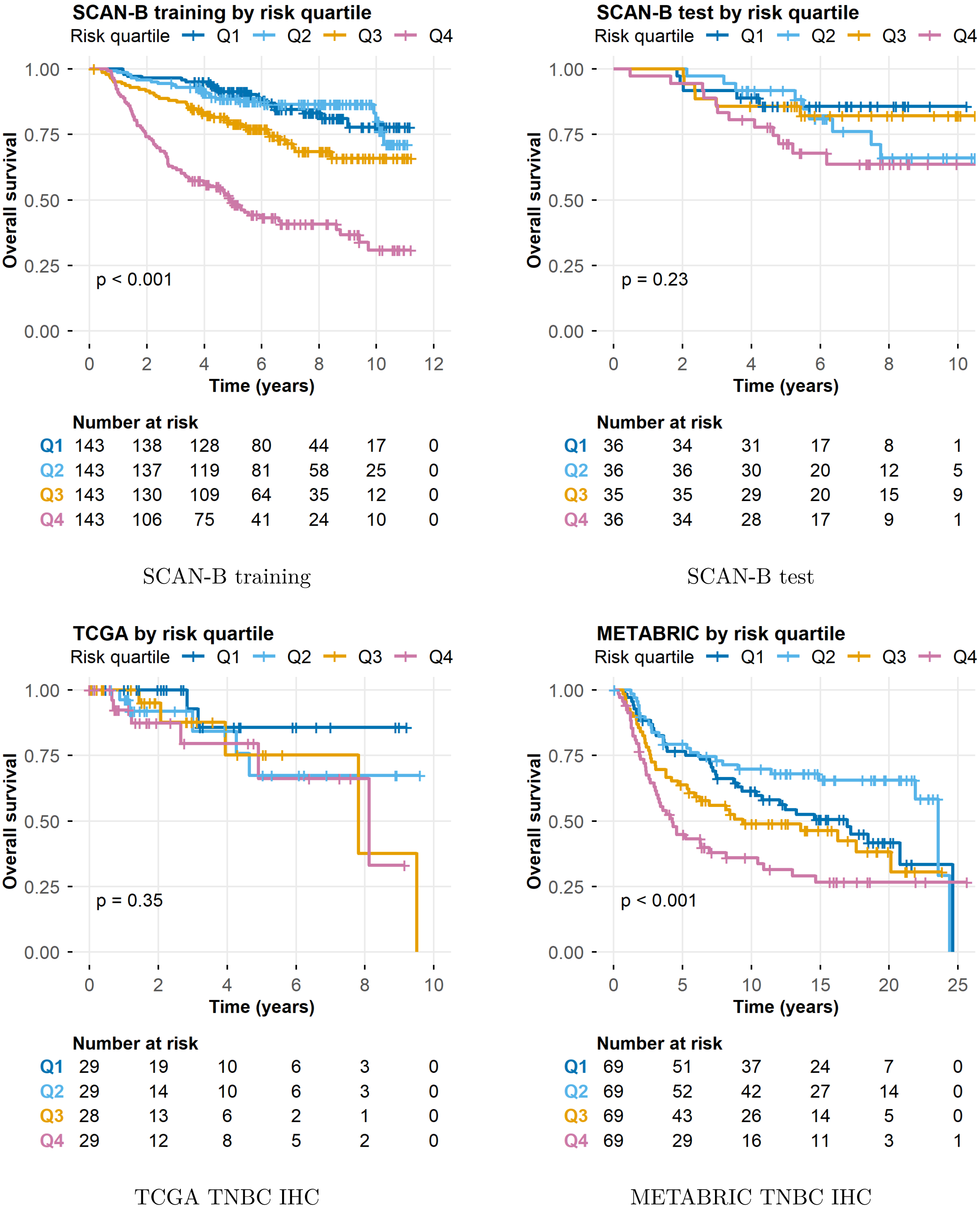


Number at risk

| | 0 | 2 | 4 | 6 | 8 | 10 | 12 |
|---|---|---|---|---|---|---|---|
| Q1 | 143 | 138 | 128 | 80 | 44 | 17 | 0 |
| Q2 | 143 | 137 | 119 | 81 | 58 | 25 | 0 |
| Q3 | 143 | 130 | 109 | 64 | 35 | 12 | 0 |
| Q4 | 143 | 106 | 75 | 41 | 24 | 10 | 0 |

SCAN-B training



Number at risk

| | 0 | 2 | 4 | 6 | 8 | 10 |
|---|---|---|---|---|---|---|
| Q1 | 36 | 34 | 31 | 17 | 8 | 1 |
| Q2 | 36 | 36 | 30 | 20 | 12 | 5 |
| Q3 | 35 | 35 | 29 | 20 | 15 | 9 |
| Q4 | 36 | 34 | 28 | 17 | 9 | 1 |

SCAN-B test



Number at risk

| | 0 | 2 | 4 | 6 | 8 | 10 |
|---|---|---|---|---|---|---|
| Q1 | 29 | 19 | 10 | 6 | 3 | 0 |
| Q2 | 29 | 14 | 10 | 6 | 3 | 0 |
| Q3 | 28 | 13 | 6 | 2 | 1 | 0 |
| Q4 | 29 | 12 | 8 | 5 | 2 | 0 |

TCGA TNBC IHC



Number at risk

| | 0 | 5 | 10 | 15 | 20 | 25 |
|---|---|---|---|---|---|---|
| Q1 | 69 | 51 | 37 | 24 | 7 | 0 |
| Q2 | 69 | 52 | 42 | 27 | 14 | 0 |
| Q3 | 69 | 43 | 26 | 14 | 5 | 0 |
| Q4 | 69 | 29 | 16 | 11 | 3 | 1 |

METABRIC TNBC IHC

Figure S6: Kaplan–Meier overall survival by risk quartile in SCAN-B training, SCAN-B test, TCGA and METABRIC. Four-group log-rank $p$-values are shown in each panel ($p < 0.001$ in SCAN-B training, which is in-sample, 0.23 in SCAN-B test, 0.35 in TCGA and $p < 0.001$ in METABRIC). FUSCC is omitted because its endpoint is RFS rather than OS, and the Wang cohort is omitted because its survival analyses used the continuous score only.

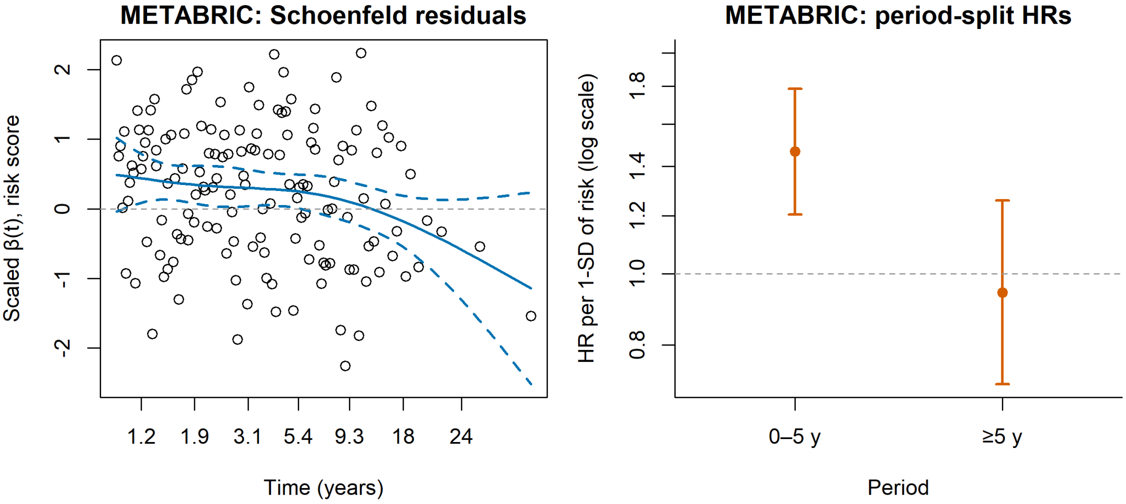


Figure S7: Proportional hazards sensitivity in METABRIC. Left: scaled Schoenfeld residuals for the risk score over time, with $\beta(t)$ declining over follow-up and crossing zero only after more than a decade, where the confidence band is wide and includes zero. Right: period-split hazard ratio (0–5 y versus $\geq 5$ y) with 95% CIs. The early-window effect is significant, and the late-window estimate (HR 0.94, 0.71–1.26) is compatible with no residual effect, although it does not exclude a modest one.

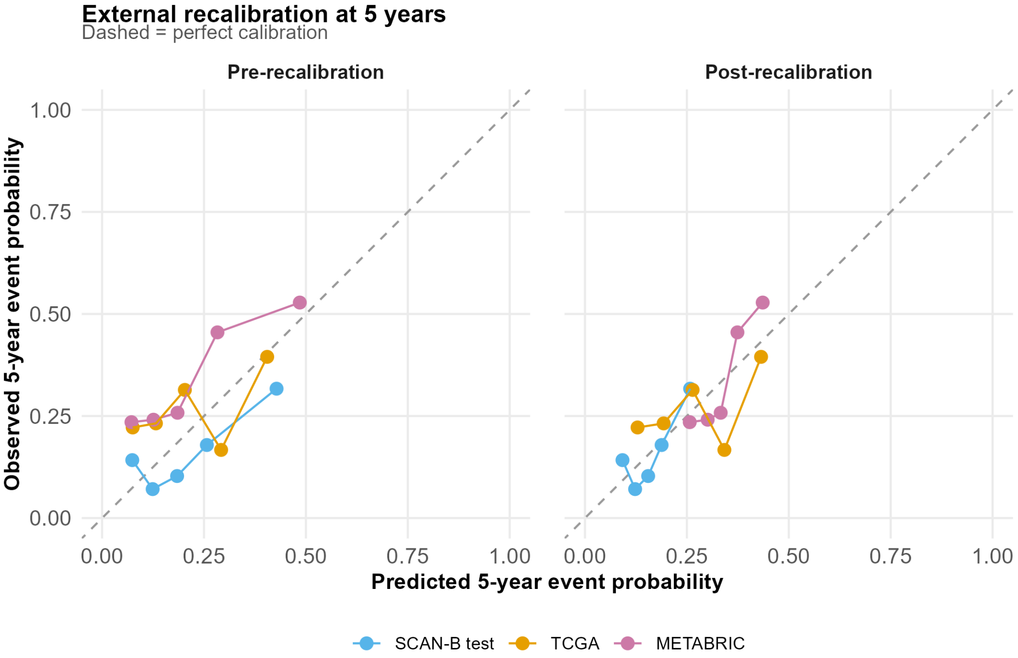


Figure S8: External recalibration at 5 years using an intercept-and-slope update. Pre-recalibration (left) shows miscalibration in the external cohorts, with observed mortality above the prediction in every METABRIC risk group and in three of the five TCGA risk groups, and post-recalibration (right) moves each cohort towards the diagonal.

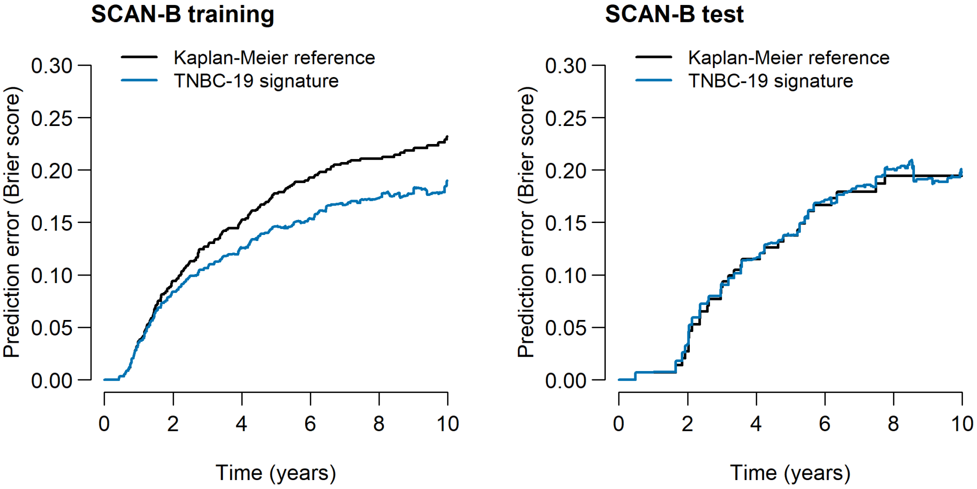


Figure S9: Time-dependent Brier score (prediction error) of the signature in SCAN-B. The panels show SCAN-B training (left) and SCAN-B test (right) and compare the signature with a covariate-free Kaplan–Meier reference. In the training set (in-sample) the signature lowers prediction error, and in the test set it performs comparably to that reference.

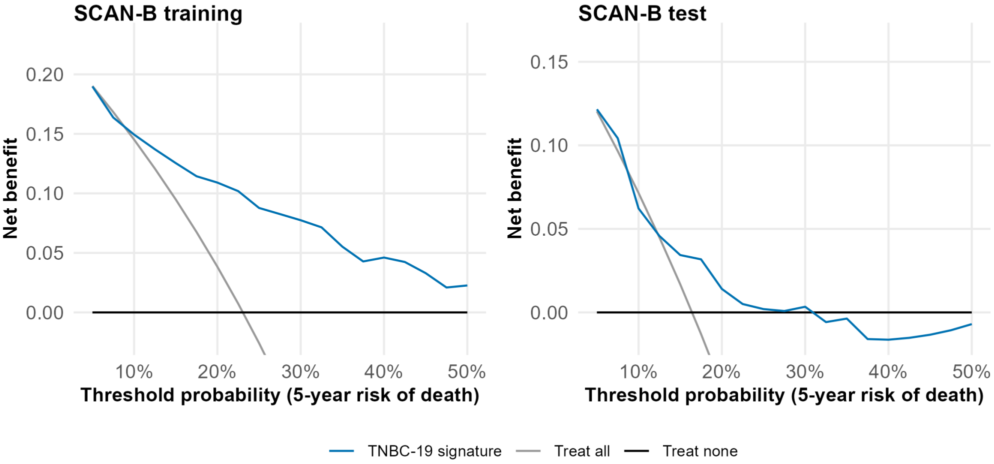


Figure S10: Decision curve analysis in SCAN-B training (left, in-sample) and SCAN-B test (right). Net benefit of the TNBC-19 score against the treat-all and treat-none strategies across 5-year risk thresholds. In the test cohort the signature yields positive net benefit over both reference strategies across a threshold range of approximately 15%–30%.

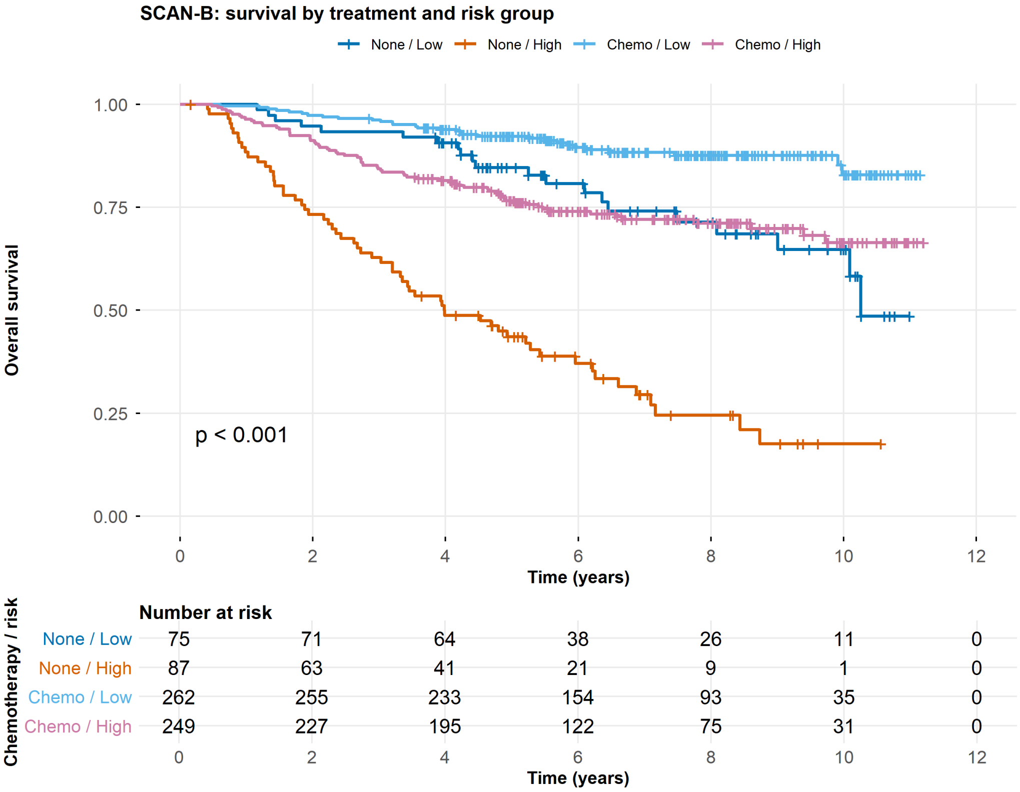


**Number at risk**

| Chemotherapy / risk | 0 | 2 | 4 | 6 | 8 | 10 | 12 |
|---|---|---|---|---|---|---|---|
| None / Low | 75 | 71 | 64 | 38 | 26 | 11 | 0 |
| None / High | 87 | 63 | 41 | 21 | 9 | 1 | 0 |
| Chemo / Low | 262 | 255 | 233 | 154 | 93 | 35 | 0 |
| Chemo / High | 249 | 227 | 195 | 122 | 75 | 31 | 0 |

**Time (years)**

Figure S11: Overall survival by chemotherapy receipt and risk group in the full SCAN-B cohort. Chemotherapy was adjuvant or neoadjuvant (511 treated and 162 untreated patients) and risk groups come from a median split. The median is computed on the same pooled training and test patients, so the split is in-sample. The $p$-value printed in the panel is the four-group log-rank test across the treatment by risk strata. Chemotherapy was not randomised, and the interaction between the score and chemotherapy was not significant (likelihood-ratio $p = 0.48$).

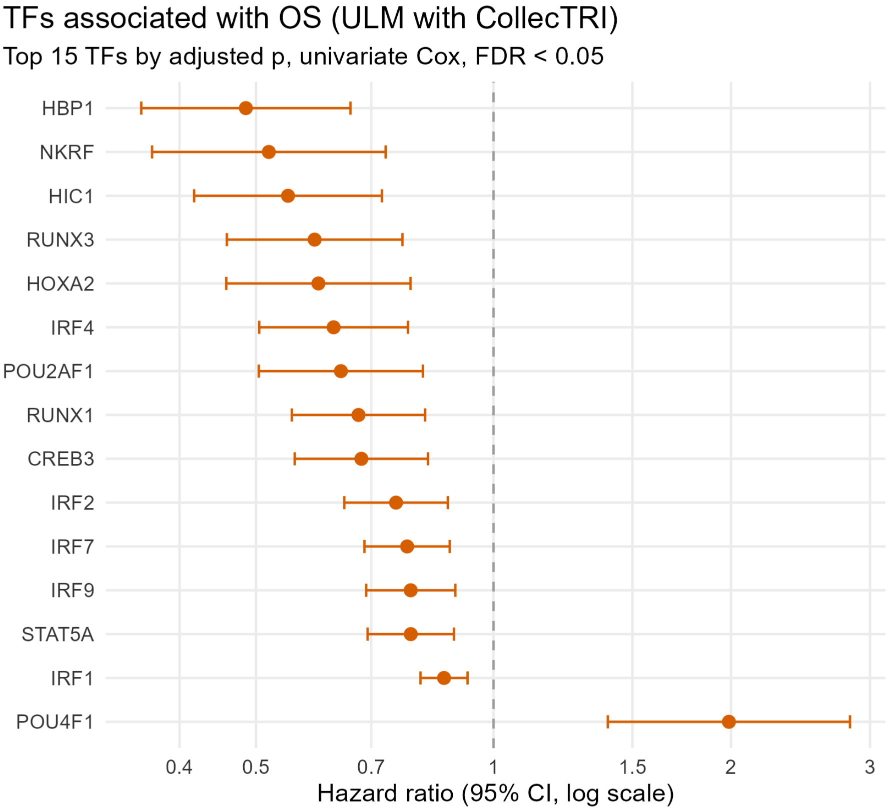


Figure S12: The 15 transcription factors most significantly associated with OS in SCAN-B. Associations are from univariate Cox models with BH FDR $< 0.05$. Protective TFs (HR $< 1$) predominate and are enriched for interferon regulators and lymphocyte lineage factors.

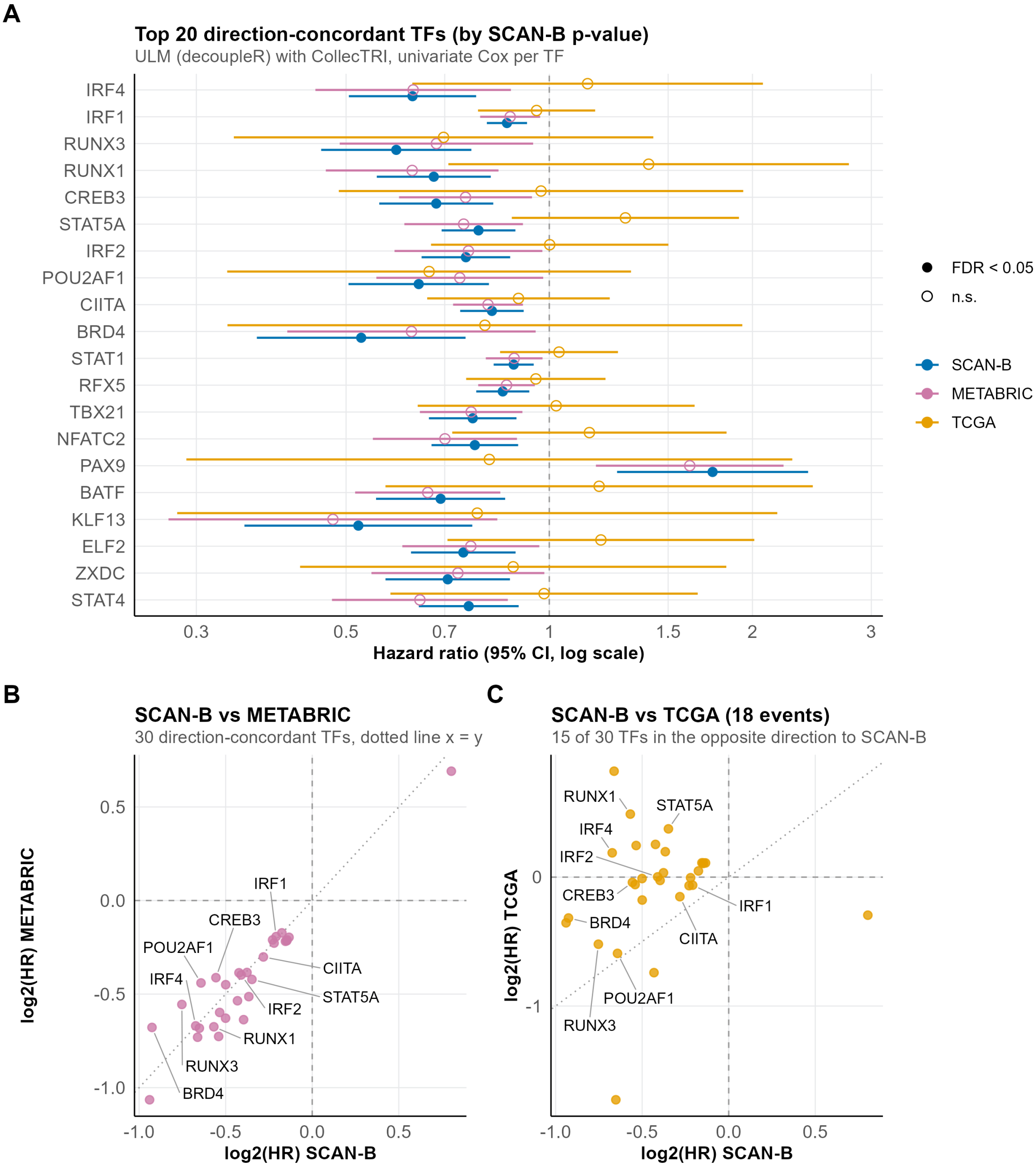



Figure S13: Transcription factor activity associated with overall survival across cohorts. (A) Hazard ratios (univariate Cox) in SCAN-B, METABRIC and TCGA for the 20 direction-concordant TFs with the smallest SCAN-B $p$-values, with activities inferred by ULM with the CollecTRI regulon in the full SCAN-B cohort. Filled dots indicate FDR $< 0.05$ within cohort and open dots are non-significant. (B) $\log_2$ HR in SCAN-B against METABRIC for the 30 direction-concordant TFs (SCAN-B FDR $< 0.05$ and same direction with nominal $p < 0.05$ in METABRIC). (C) Same for TCGA (18 events). The set does not replicate there: 15 of the 30 TFs have the opposite direction to SCAN-B, the proportion expected by chance, and none survives BH correction within TCGA.

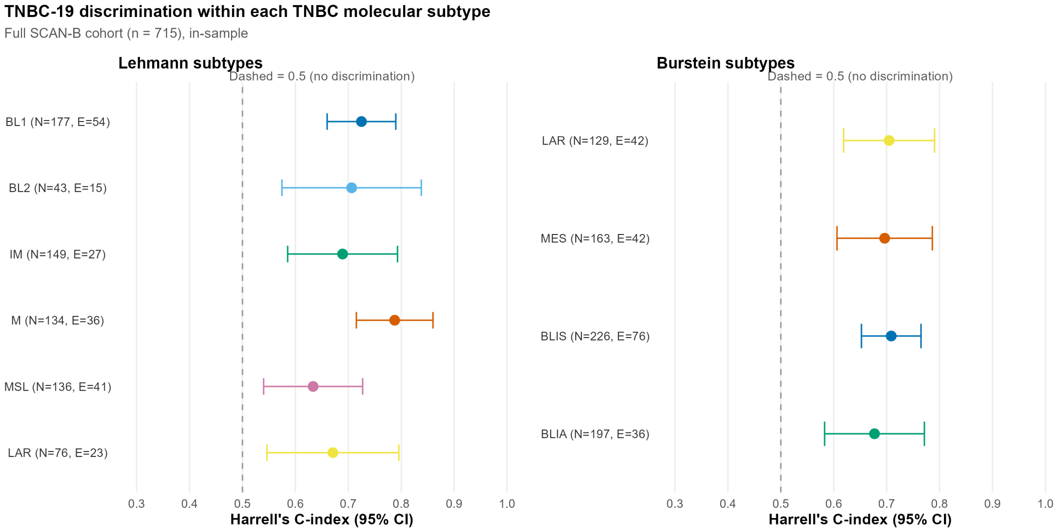


Figure S14: Harrell's $C$-index of the TNBC-19 risk score within each TNBC subtype in SCAN-B. Estimates come from the full SCAN-B cohort (n = 715) and are in-sample, because 572 of these patients belong to the training set, so they are optimistic in absolute terms. All subtype confidence intervals are above $C = 0.5$, with discrimination strongest in Lehmann M (0.788) and weakest in Lehmann MSL (0.634). Burstein subtypes are uniform (range 0.677–0.709).

### References


1. Wang X, Venet D, Lifrange F, Larsimont D, Rediti M, Stenbeck L, et al. Spatial transcriptomics reveals substantial heterogeneity in triple-negative breast cancer with potential clinical implications. Nat Commun. 2024;15:10232. https://doi.org/10.1038/s41467-024-54145-w.

2. Alsaleem MA, Ball G, Toss MS, Raafat S, Aleskandarany M, Joseph C, et al. A novel prognostic two-gene signature for triple negative breast cancer. Mod Pathol. 2020;33(11):2208-20. https://doi.org/10.1038/s41379-020-0563-7.

3. Chen C, Lin C-J, Li S-Y, Hu X, Shao Z-M. Identification of a novel signature with prognostic value in triple-negative breast cancer through clinico-transcriptomic analysis. Ann Transl Med. 2022;10(20):1095. https://doi.org/10.21037/atm-22-1931.

4. Liu J, Ling Y, Su N, Li Y, Tian S, Hou B, et al. A novel immune checkpoint-related gene signature for predicting overall survival and immune status in triple-negative breast cancer. Transl Cancer Res. 2022;11(1):181-92. https://doi.org/10.21037/tcr-21-1455.

5. Pu S, Zhou Y, Xie P, Gao X, Liu Y, Ren Y, et al. Identification of necroptosis-related subtypes and prognosis model in triple negative breast cancer. Front Immunol. 2022;13:964118. https://doi.org/10.3389/fimmu.2022.964118.

6. Wu S, Pan R, Lu J, Wu X, Xie J, Tang H, et al. Development and verification of a prognostic ferroptosis-related gene model in triple-negative breast cancer. Front Oncol. 2022;12:896927. https://doi.org/10.3389/fonc.2022.896927.

7. Zhu B, Wang S, Wang R, Wang X. Identification of molecular subtypes and a six-gene risk model related to cuproptosis for triple negative breast cancer. Front Genet. 2022;13:1022236. https://doi.org/10.3389/fgene.2022.1022236.

8. Gul S, Pang J, Yuan H, Chen Y, Yu Q, Wang H, et al. Stemness signature and targeted therapeutic drugs identification for triple negative breast cancer. Sci Data. 2023;10(1):815. https://doi.org/10.1038/s41597-023-02709-8.

9. Zhang B, Zhao R, Wang Q, Zhang Y-J, Yang L, Yuan Z-J, et al. An EMT-related gene signature to predict the prognosis of triple-negative breast cancer. Adv Ther. 2023;40(10):4339-57. https://doi.org/10.1007/s12325-023-02577-z.

10. Conte B, Brasó-Maristany F, Hernández AR, Pascual T, Villacampa G, Schettini F, et al. A 14-gene B-cell immune signature in early-stage triple-negative breast cancer (TNBC): a pooled analysis of seven studies. EBioMedicine. 2024;102:105043. https://doi.org/10.1016/j.ebiom.2024.105043.

11. Sato K, Miura K, Tamori S, Akimoto K. Identification of a gene expression signature to predict the risk of early recurrence and the degree of immune cell infiltration in triple-negative breast cancer. Cancer Genomics Proteomics. 2024;21(3):316-26. https://doi.org/10.21873/cgp.20450.

12. Song X-Q, Shao Z-M. Identification of immune-related prognostic biomarkers in triple-negative breast cancer. Transl Cancer Res. 2024;13(4):1707-20. https://doi.org/10.21037/tcr-23-1554.
